# Derivation of 0/1-Hour and 0/2-Hour Algorithms for the Updated SPINCHIP Point-of-Care High-Sensitivity Cardiac Troponin I Assay

**DOI:** 10.64898/2026.12.18.26369965

**Authors:** Koray Durak, Pedro Lopez-Ayala, Luca Koechlin, Jasper Boeddinghaus, Gabrielle Huré, Ivo Strebel, Christos Bounos, Paolo Bima, Luca Crisanti, Noe Schaub, Kristian Damke, Dimitri Bendik, Lourdes Herraiz-Recuenco, Òscar Miró, F. Javier Martin-Sanchez, Beata Morawiec-Migas, Dagmar I. Keller, Michael Christ, Didier Poirault, Pierre-Géraud Claret, Marianne Nordlund Broughton, Birgitte Booij, Felix Mahfoud, Christian Mueller, the APACE investigators

## Abstract

**Background:** The calibration of the SPINCHIP high-sensitivity cardiac troponin I (hs-cTnI) point-of-care (POC) assay was modified during transition to commercial manufacturing, which requires derivation of assay-specific cutoffs for the 0/1- and 0/2-hour pathways.

**Methods:** Adult patients presenting to the emergency department with acute chest discomfort were enrolled in an international, diagnostic, multicenter study. The final diagnosis was centrally adjudicated by two independent cardiologists, blinded to hs-cTnI-SPINCHIP concentrations. We assessed agreement and discrimination between the precommercial and the updated assay and derived and internally validated assay-specific cutoffs for the updated version.

**Results:** Among 1,196 patients, 228 (19.1%) had a non-ST-segment elevation myocardial infarction (NSTEMI). The area under the receiver-operating characteristic curve (AUC) of the updated hs-cTnI-SPINCHIP was 0.938 (95% CI: 0.923-0.952), compared with 0.937 (95% CI: 0.923-0.952) for the precommercial assay. A concentration <5 ng/L at presentation (if chest pain onset >3h) or <6 ng/L together with a 0/1h delta <4 ng/L ruled out 50.1% of patients with a sensitivity of 100% (95% CI: 97.8-100) and a negative predictive value (NPV) of 100% (95% CI: 99.1-100). A concentration ≥55 ng/L or a 0/1h delta ≥15 ng/L ruled in 22.8% with a specificity of 92.8% (95% CI: 90.6-94.5) and a positive predictive value (PPV) of 74.9% (95% CI: 68.3-80.5). Findings were comparable for the 0/2h-algorithm, internal validation, and 5-year prognostic endpoints.

**Conclusions:** The updated CE-marked SPINCHIP hs-cTnI POC assay had very high diagnostic accuracy. Its assay-specific 0/1h and 0/2h-pathways achieved very high sensitivity and specificity.

## Introduction

More than 30 million patients worldwide present to the emergency department (ED) with symptoms suggestive of acute myocardial infarction (MI) each year.^1^ Given the importance of early diagnosis and treatment initiation, diagnostic high-sensitivity cardiac troponin (hs-cTn)-based pathways for rapid and accurate rule-out and/or rule-in of MI were developed.^2–4^ They accelerate the diagnosis of MI and provide substantial medical and economic benefits.^5–7^ However, a large randomized controlled trial including 67,624 patients in 19 hospitals and an accompanying meta-analysis comprising 110,933 patients in 46 hospitals recently showed that implementation of the 0/1h-pathway using central laboratory assays did not reduce ED length of stay as compared to the traditional 0/3h-pathway. These findings were thought to be at least in part due to the rather long turn-around times associated with central laboratory assays, which exceed 1h in many hospitals and may limit the benefits of accelerated diagnostic pathways.^8–10^

Recently developed hs-cTn point-of-care (POC) assays, by obviating the need for sample transportation and centrifugation, have a turn-around time of only about 10 minutes and thereby facilitate the implementation of the 0/1h-pathway and further accelerate the early diagnosis of MI.^10^ However, prior to the clinical implementation of each POC hs-cTn assay, assay-specific algorithms meeting predefined performance criteria for rule-out and rule-in of MI need to be derived.^11–15^ Such cutoffs have not yet been established for the updated commercial hs-cTnI-SPINCHIP assay, which was recalibrated as compared to the precommercial version to improve lot-to-lot consistency.^16–18^

We therefore aimed to: I) evaluate the agreement between the precommercial and the updated hs-cTnI-SPINCHIP assay; II) compare the diagnostic discrimination of the updated commercial hs-cTnI-SPINCHIP with the precommercial hs-cTnI-SPINCHIP and the established central laboratory hs-cTnI-Architect assay; and III) derive and internally validate assay-specific cutoffs for hs-cTnI-SPINCHIP 0/1h- and 0/2h-algorithms using the updated assay, including their prognostic performance.

## Methods

### Study design and population

This study was a secondary analysis of the Advantageous Predictors of Acute Coronary Syndromes Evaluation (APACE, ClinicalTrials.gov Identifier: NCT00470587) study, a prospective, multicenter, international diagnostic study conducted in 12 centers across five European countries.^16,19,20^ The APACE study had the prespecified aim to investigate the diagnostic performance of new biomarkers, including hs-cTn assays, in adult patients presenting with symptoms suggestive of MI to the ED. Patients were eligible for inclusion if they were ≥18 years of age, presented to the ED with symptoms suggestive of MI, and provided written informed consent. General exclusion criteria for the APACE study were terminal kidney failure on chronic dialysis and cardiogenic shock.

For this analysis, consecutively enrolled patients between 03/2014 and 11/2016 were selected for the measurement of the updated hs-cTnI-SPINCHIP assay, a larger number of patients was available compared to the previous study of the precommercial assay.^16^ Patients were excluded if: 1) blood samples were hemolytic (≥2 g/dL); 2) the final diagnosis remained unclear even after central adjudication and hs-cTnI-Architect was elevated, thereby possibly indicating MI; and 3) no measurement of the updated hs-cTnI-SPINCHIP was available at ED presentation (**Figure S1**). For the comparison of the diagnostic performance and the derivation of assay-specific cutoffs, patients with ST-segment elevation myocardial infarction (STEMI) were excluded. Derivation of the hs-cTnI-SPINCHIP 0/1h- and 0/2h-algorithms was performed in patients with available hs-cTnI-SPINCHIP concentrations at presentation (0h) and at 1h or 2h, respectively.

The study was performed in accordance with the Declaration of Helsinki and was approved by the local ethics committees of all participating institutions, including the Ethikkommission Nordwest- und Zentralschweiz (EKNZ; Reg.-Nr. 280/05). Written informed consent was obtained from all patients. Reporting adhered to the Standards for Reporting of Diagnostic Accuracy Studies (STARD) statement (**Table S1**).^21^

### Adjudication of the final diagnosis

The method of central adjudication in the APACE study has been described in detail elsewhere.^16,19,20^ In brief, the final diagnosis underlying the key symptom leading to ED presentation was adjudicated by two independent cardiologists and categorized as MI (type 1 and type 2), unstable angina, noncardiac chest pain, cardiac but noncoronary disease (e.g., myocarditis, takotsubo syndrome, heart failure, pericarditis), and symptoms of unknown origin with normal hs-cTn concentrations. Adjudication was performed according to current guidelines and the Fourth Universal Definition of MI, including all clinical data (including imaging) up to 3 months of follow-up and study-specific data including chest pain characteristics and serial measurements of hs-cTnI-Architect in addition to the clinically available serial hs-cTnT/I measurements.^22,23^ In cases of disagreement, a third senior cardiologist was consulted to reach a final decision. The adjudicators were blinded to hs-cTnI-SPINCHIP concentrations.

### Blood samples and laboratory methods

Blood samples were collected at presentation (0h) and at 1, 2, 3, and 6h after presentation. Serial sampling was discontinued in cases of discharge from the ED or transfer to another unit. Measurements were performed in lithium-heparin plasma samples collected at the same time, which were frozen at −80 °C for later measurement in a core laboratory blinded to all clinical information. Measurements with the updated commercial hs-cTnI-SPINCHIP assay were performed in July 2026. Measurements with the precommercial hs-cTnI-SPINCHIP assay were performed between March 17, 2023, and April 12, 2023, as described previously.^16^ Analytical details of hs-cTnI-Architect have been described elsewhere.^24^

The SPINCHIP platform (bioMérieux, formerly SpinChip Diagnostics) consists of the SPINCHIP Analyzer and the SPINCHIP hs-cTnI test, a single-use fluorescence immunoassay for the quantitative determination of cTnI in capillary finger-prick blood, Li-Heparin venous whole blood, and Li-Heparin plasma. The self-contained test cartridge has an integrated capillary for hygienic collection of the 14-µL sample, contains all reagents required for the analysis, and is placed in the fully automated benchtop SPINCHIP Analyzer. Within the cartridge, dual-axis centrifugation separates plasma from cellular components and reconstitutes the dried assay reagents; cTnI is captured by antibody-coated beads and detected by fluorescently labelled antibodies, and the fluorescent signal is directly proportional to the cTnI concentration in the sample. The result is displayed within 10 minutes.^16,18^

For this study, the updated commercial CE-marked SPINCHIP hs-cTnI test was used. During transfer to commercial manufacturing prior to CE marking, the calibration strategy was refined to incorporate both recombinant cTnI material and patient-sample-based quality control material, to improve manufacturing consistency and minimize lot-to-lot variability.

For Li-Heparin plasma, the updated commercial SPINCHIP hs-cTnI test has a limit of detection of 0.8 ng/L, a limit of quantification of 1.1 ng/L at a coefficient of variation (CV) ≤20%, and an analytical measuring range of 1.1–9,000 ng/L. The overall 99th percentile upper reference limit was 14 ng/L (10 ng/L for women and 16 ng/L for men), with corresponding CVs of 5.8%, 6.3%, and 5.6%, respectively, and 88.7% of healthy individuals had measurable concentrations above the limit of detection.^18^

### Endpoints

The primary diagnostic endpoint was index non–ST-segment elevation myocardial infarction (NSTEMI) (type 1 or type 2; or type 4b and 4c if resulting in new admission to the ED). Prognostic endpoints were all-cause death and the composite of cardiovascular death or MI within 5 years. Follow-up was conducted at 3, 12, 24, and 60 months after discharge through telephone contact or written correspondence, and the cause of death was determined using hospital records, family physician documentation, or national death registries. For the prognostic analyses, patients were included only once (first presentation).

### Derivation and internal validation of the ESC 0/1h- and ESC 0/2h-algorithm

Assay-specific cutoffs for the updated assay were derived according to the concept of the European Society of Cardiology (ESC) hs-cTn 0/1h- and 0/2h-algorithms^23^ in a derivation and internal validation design. All eligible patients were used for deriving the new cutoffs. Delta values refer to the absolute (unsigned) change between the hs-cTnI-SPINCHIP concentration at presentation and after 1h or 2h, respectively. Target sensitivity and negative predictive value (NPV) for rule-out were ≥99.0% and ≥99.5%, respectively; target positive predictive value (PPV) for rule-in was ≥70.0%.^23^ Candidate cutoff combinations were evaluated using predefined grids. Among combinations meeting the rule-out targets, the combination classifying the largest proportion of patients as rule-out was selected; the optimized rule-out thresholds were reduced by 1 ng/L to provide a safety margin for analytical uncertainty. Among combinations meeting the rule-in target, the combination classifying the largest proportion of patients as rule-in was selected.

We assessed internal validity with a bootstrapping procedure (bootstrap validation) for a realistic estimate of the performance of the derived cutoffs in similar future patients, as recommended in the TRIPOD guidelines.^25^ The rationale for this derivation/internal validation strategy, as well as the bootstrap validation approach, has been described in detail previously.^19,26^ In brief, 500 bootstrap samples were drawn with replacement from the original cohort, and the entire cutoff derivation procedure was repeated within each bootstrap sample using the same candidate grids and selection rules. Optimism was estimated as the difference between the performance in the bootstrap and the original cohort, averaged across iterations, and subtracted from the apparent performance to obtain optimism-corrected estimates of sensitivity, NPV, specificity, PPV, and the proportions of patients triaged toward rule-out and rule-in. An optimism of the apparent performance of ≤1% was predefined to be acceptable.

### Statistical analysis

Continuous variables are reported as median (Q1–Q3) and categorical variables as count (percentage). The 95% confidence intervals (CIs) were calculated using Wilson’s method if not otherwise specified. Receiver-operating characteristic (ROC) curves were constructed for the measurements from the same sample taken at ED presentation (0h), and the corresponding areas under the curve (AUCs) were calculated. CIs of AUCs and the comparison of AUCs between the updated hs-cTnI-SPINCHIP, the precommercial hs-cTnI-SPINCHIP, and hs-cTnI-Architect were computed as described by DeLong et al.^27^ For the comparison of AUCs, only patients with all three measurements available were included. Discrimination was additionally assessed in predefined subgroups (age, sex, early and late presentation, coronary artery disease, ischemic ECG [electrocardiogram], and eGFR [estimated glomerular filtration rate]).

To evaluate the agreement between the precommercial and the updated hs-cTnI-SPINCHIP assay, measurements at ED presentation were compared in all eligible patients with both measurements available (including patients with STEMI). Only values greater than or equal to the limit of detection and less than or equal to the upper end of the measuring range of the respective assay were included. A Passing-Bablok regression model was fitted to the data, and the intercept and slope of the regression model were reported. Additionally, Bland-Altman plots were constructed displaying the absolute and relative differences (updated minus original) against the mean of both assays. All agreement analyses were performed across the whole measuring range, in patients with a mean concentration of both assays ≤55 ng/L (covering all decision cutoffs of the algorithms), and in patients with a mean concentration ≤95th percentile.

Safety of the algorithms was assessed as the sensitivity and NPV for rule-out of NSTEMI, and accuracy as the specificity and PPV for rule-in of NSTEMI. Efficacy was determined by the number of patients triaged towards rule-out or rule-in as a proportion of the total study sample. To compare the 0/1h- and 0/2h-algorithms independent of cohort composition, both algorithms were additionally applied in patients with available 1h and 2h samples. For the outcome analyses, patients were grouped according to the triage of the derived 0/1h- and 0/2h-algorithms. Five-year all-cause death was plotted in Kaplan-Meier curves and compared with the log-rank test. For the composite of cardiovascular death or MI, the cumulative incidence function method was used, taking the competing risk of noncardiovascular death into account, and Gray’s test was used for comparison between groups.^28^ All statistical comparisons were two-sided, and p-values <0.05 indicated statistically significant differences. All statistical analyses were performed using R 4.4.3 (R Foundation for Statistical Computing, Vienna, Austria)^29^ and packages (with version number) are listed in **Table S2**.

## Results

### Patient characteristics

Of 1,252 patients with measurements by both assays at presentation, including patients with STEMI, a total of 1,196 patients were eligible for the analysis of diagnostic performance, of whom 228 (19.1%) had an adjudicated NSTEMI (**Figure S1**). After exclusion of patients without available 1h or 2h concentrations of hs-cTnI-SPINCHIP, 839 and 581 patients formed the derivation cohorts of the 0/1h- and 0/2h-algorithm, respectively. Patients had a median age of 61 (Q1–Q3: 49–73) years, 456 (38.1%) were women, and 434 (36.3%) were early presenters (**Table 1**).

**Table 1.**
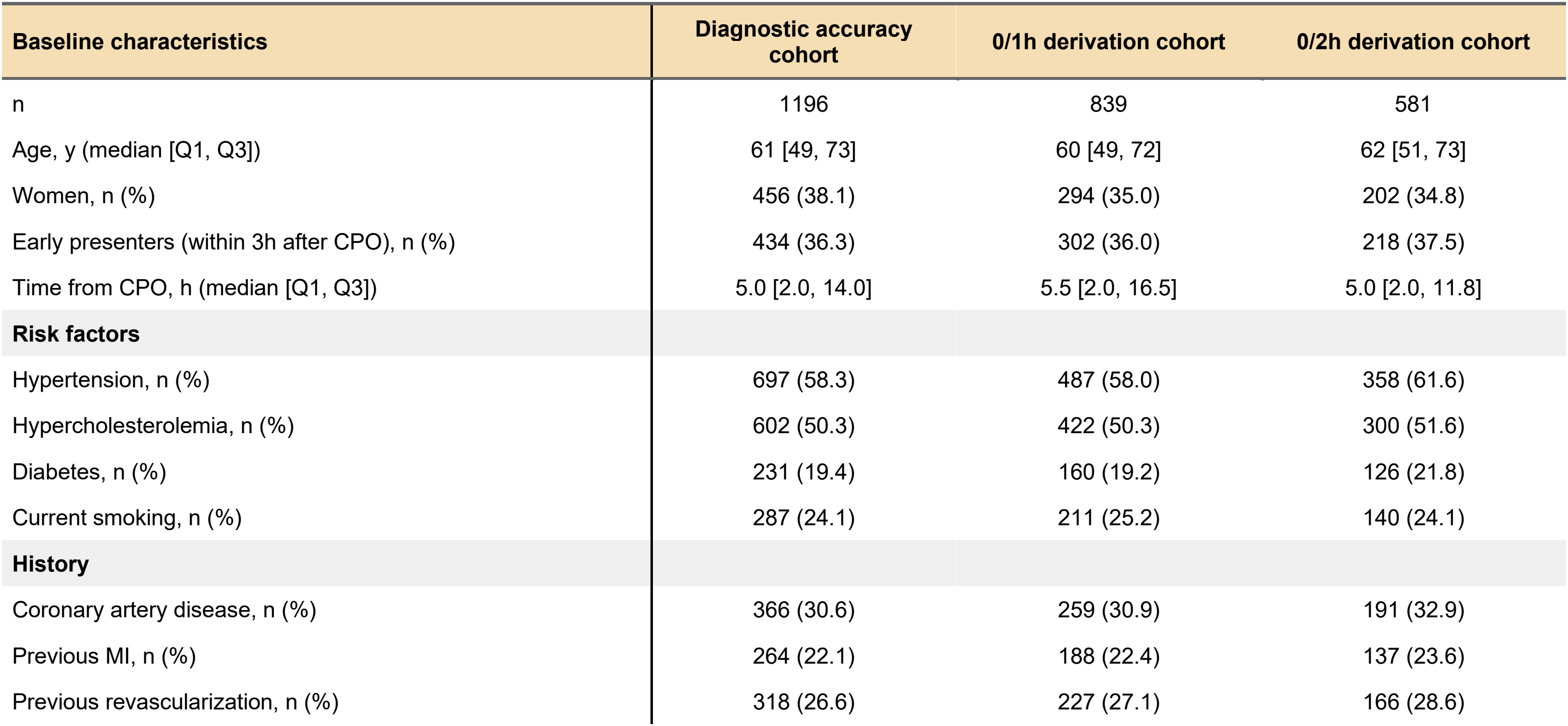
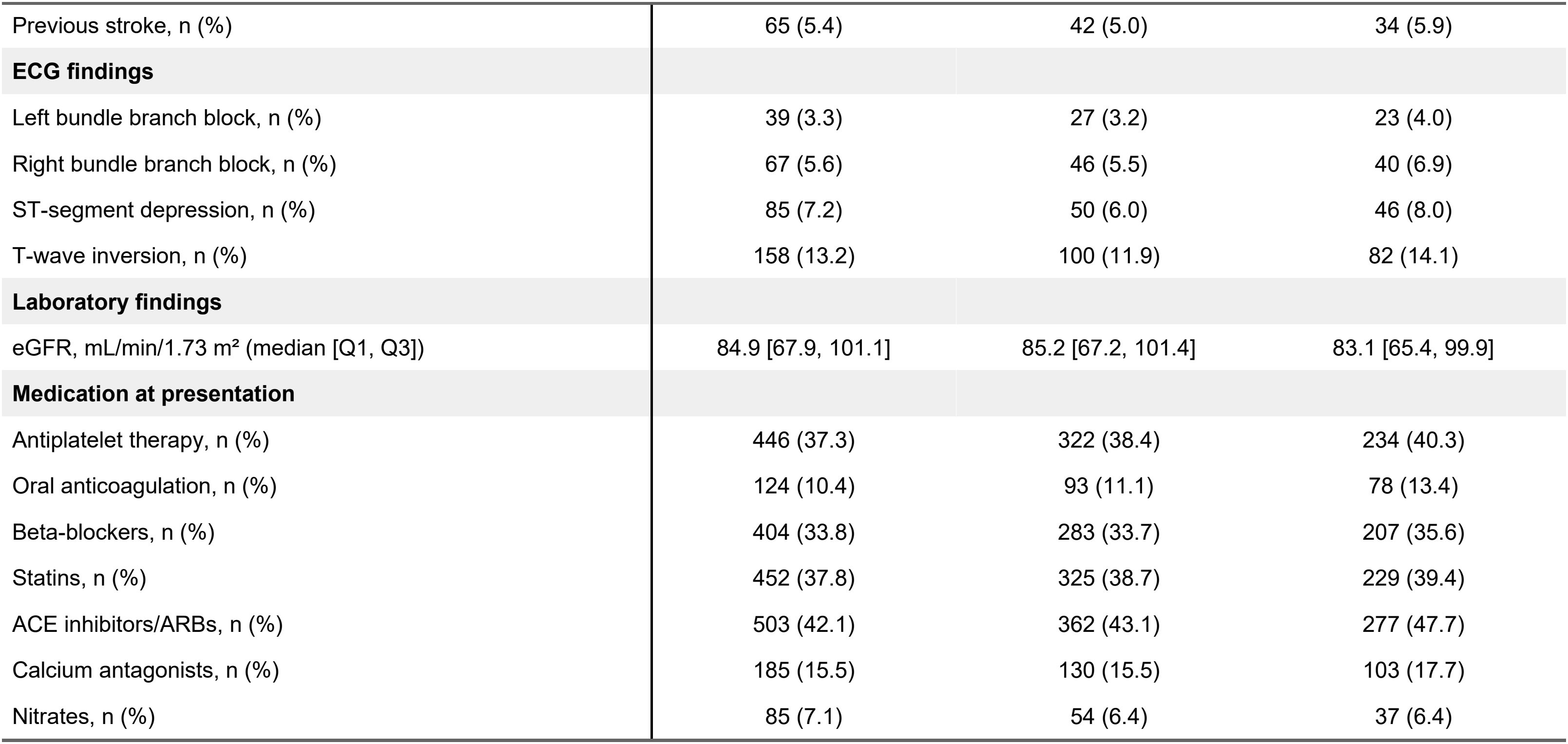
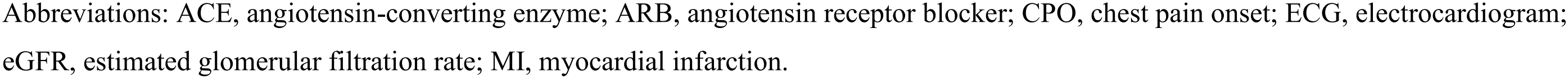
Baseline characteristics.

### Agreement between the precommercial and the updated commercial hs-cTnI-SPINCHIP assay

Of 1,252 patients, 1,178 had values within the analytical range of both assays. Across the whole measuring range, Passing-Bablok regression revealed a slope of 0.944 (95% CI: 0.937–0.950) and an intercept of −0.22 ng/L (95% CI: −0.28 to −0.17) (**Figure 1A**). The mean relative difference between the updated and the precommercial hs-cTnI-SPINCHIP was −11.8% (95% limits of agreement: −58.4% to 34.8%) (**Figure 1C**). In 930 patients with a mean concentration ≤55 ng/L, the mean absolute difference was −0.8 ng/L (95% limits of agreement: −6.2 to 4.5 ng/L), with a Passing-Bablok slope of 0.949 (95% CI: 0.935–0.962) and an intercept of −0.23 ng/L (95% CI: −0.31 to −0.18) (**Figure 1B**). Results were similar in patients with a mean concentration ≤95th percentile (**Table S3**).

**Figure 1.**
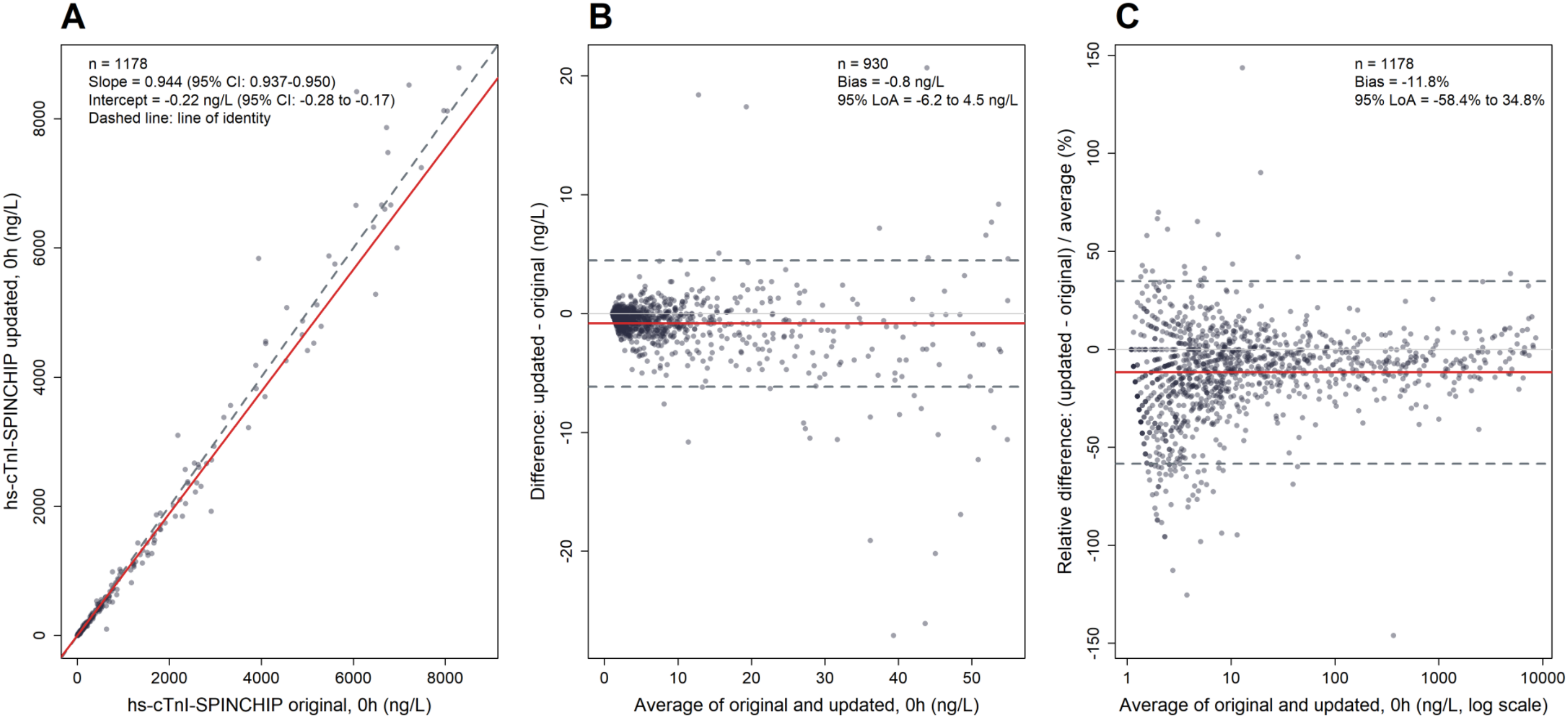
Agreement between the original/precommercial and the updated/commercial hs-cTnI-SPINCHIP assay. (A) Passing-Bablok regression of hs-cTnI-SPINCHIP concentrations measured with the updated/commercial versus the original/precommercial assay in the same samples at ED presentation (n=1,178). Bland-Altman plots displaying (B) the absolute differences (updated minus precommercial) in patients with a mean concentration of both assays ≤55 ng/L (n=930) and (C) the relative differences across the whole measuring range (n=1,178). Dashed lines: line of identity (A) and 95% limits of agreement (B, C). Abbreviations: hs-cTnI, high-sensitivity cardiac troponin I; LoA, limits of agreement.

### Adjudicated diagnoses and hs-cTnI-SPINCHIP concentrations at ED presentation

Among 1,252 patients with an adjudicated final diagnosis, 284 (22.7%) had an MI (of which 228 patients had an NSTEMI and 56 patients had a STEMI), 92 patients had unstable angina, 191 patients had a cardiac cause but noncoronary pathology, 664 patients had noncardiac chest pain, and 21 patients had an unknown cause. Patients with adjudicated MI (STEMI or NSTEMI) had a median hs-cTnI-SPINCHIP concentration at presentation of 217.0 ng/L (Q1–Q3: 53.6–1444.3 ng/L), and hs-cTnI-SPINCHIP concentrations were significantly higher in patients with MI compared with patients with other diagnoses (P<0.001; **Figure 2**).

**Figure 2.**
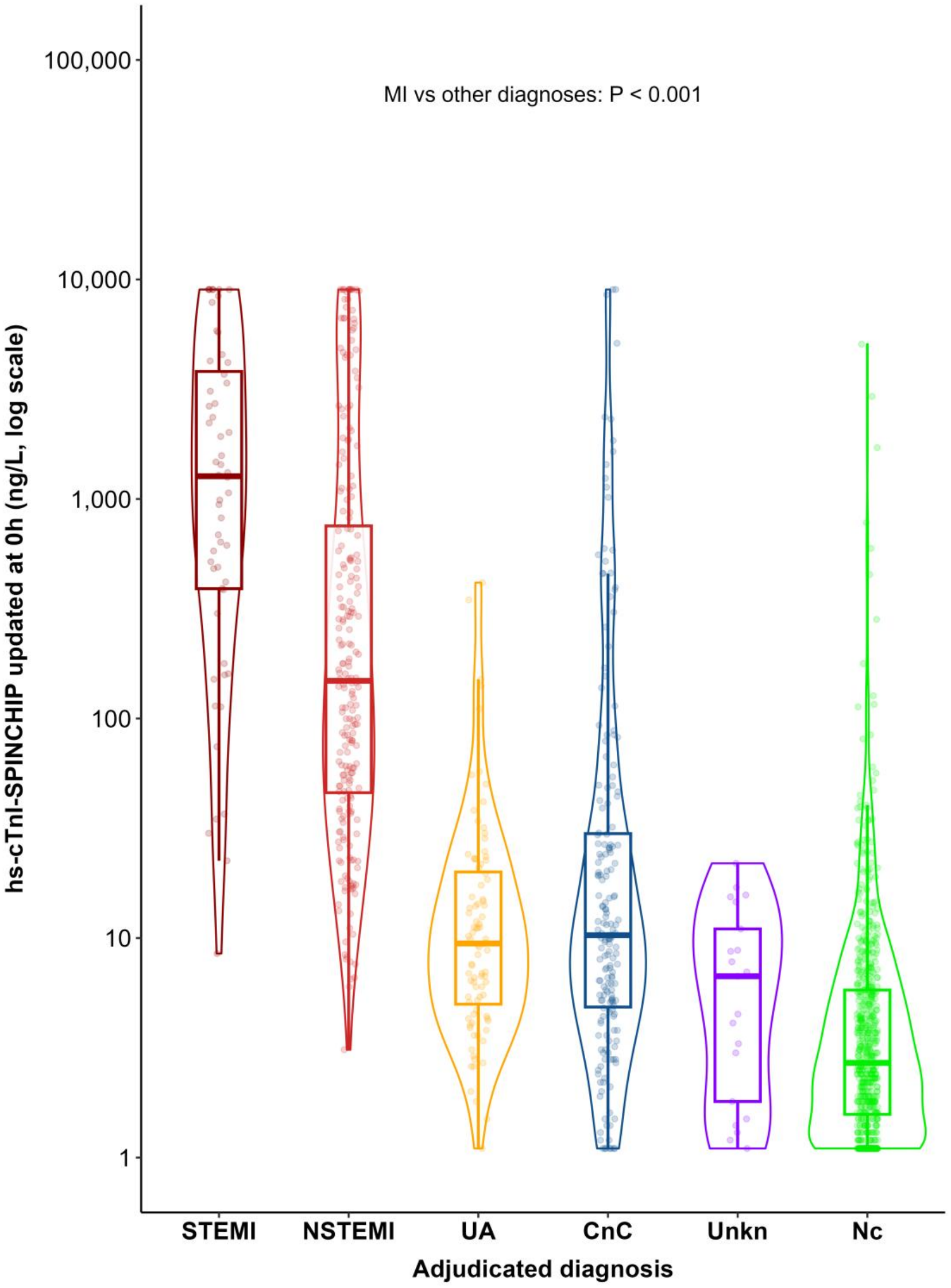
hs-cTnI-SPINCHIP concentrations according to adjudicated diagnoses. Violin plots showing the updated/commercial hs-cTnI-SPINCHIP concentrations at ED presentation (0 hour) according to adjudicated diagnoses (n=1,252). The y-axis is log-transformed. The p-value is calculated with a Mann-Whitney-U-test. Abbreviations: CnC, cardiac cause without coronary pathology; ED, emergency department; hs-cTnI, high-sensitivity cardiac troponin I; Nc, non-cardiac cause; NSTEMI, non–ST-segment elevation myocardial infarction; STEMI, ST-segment elevation myocardial infarction; UA, unstable angina; Unkn, Unknown or unclear diagnosis.

### Diagnostic discrimination at presentation for NSTEMI

In 1,192 patients with all three measurements available, the AUC was 0.938 (95% CI: 0.923–0.952) for the updated commercial hs-cTnI-SPINCHIP, 0.937 (95% CI: 0.923–0.952) for the precommercial hs-cTnI-SPINCHIP (P=0.753), and 0.933 (95% CI: 0.918–0.947) for hs-cTnI-Architect (P=0.412) (**Figure 3**). In early presenters (n=432), the AUC was 0.898 (95% CI: 0.867–0.929), 0.900 (95% CI: 0.868–0.931), and 0.889 (95% CI: 0.855–0.922), respectively. Diagnostic discrimination was consistent across all predefined subgroups (**Table S4 and Figure S2**).

**Figure 3.**
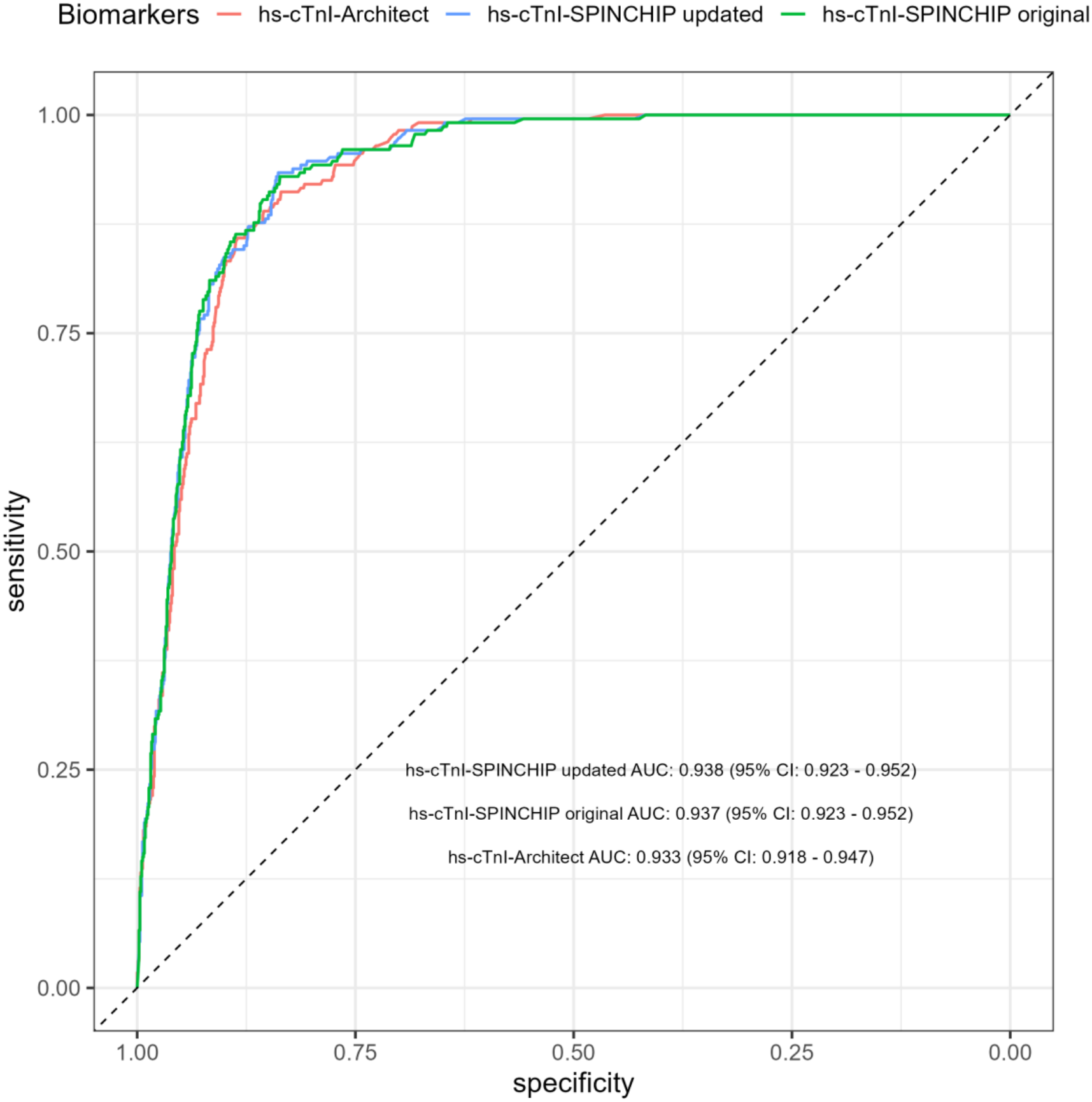
Diagnostic discrimination at presentation for NSTEMI. Receiver-operating characteristic curves describing the diagnostic discrimination at presentation of the updated/commercial hs-cTnI-SPINCHIP, the original/precommercial hs-cTnI-SPINCHIP, and hs-cTnI-Architect in patients with all three measurements available (n=1,192). Abbreviations: AUC, area under the curve; hs-cTnI, high-sensitivity cardiac troponin I; NSTEMI, non–ST-segment elevation myocardial infarction.

### Single-cutoff rule-out for NSTEMI

In 1,196 patients (including early presenters), 100% sensitivity (95% CI: 98.3–100) and 100% NPV (95% CI: 99.0–100) for rule-out of NSTEMI were achieved with a single cutoff of <3 ng/L hs-cTnI-SPINCHIP. This cutoff ruled out 393 (32.9%) of 1,196 patients (**Figure 4**). When early presenters are not eligible for direct rule-out, the same cutoff ruled out 232 (19.4%) of 1,196 patients with a sensitivity of 100% (95% CI: 98.3–100) and an NPV of 100% (95% CI: 98.4–100) (**Figure S3**).

**Figure 4.**
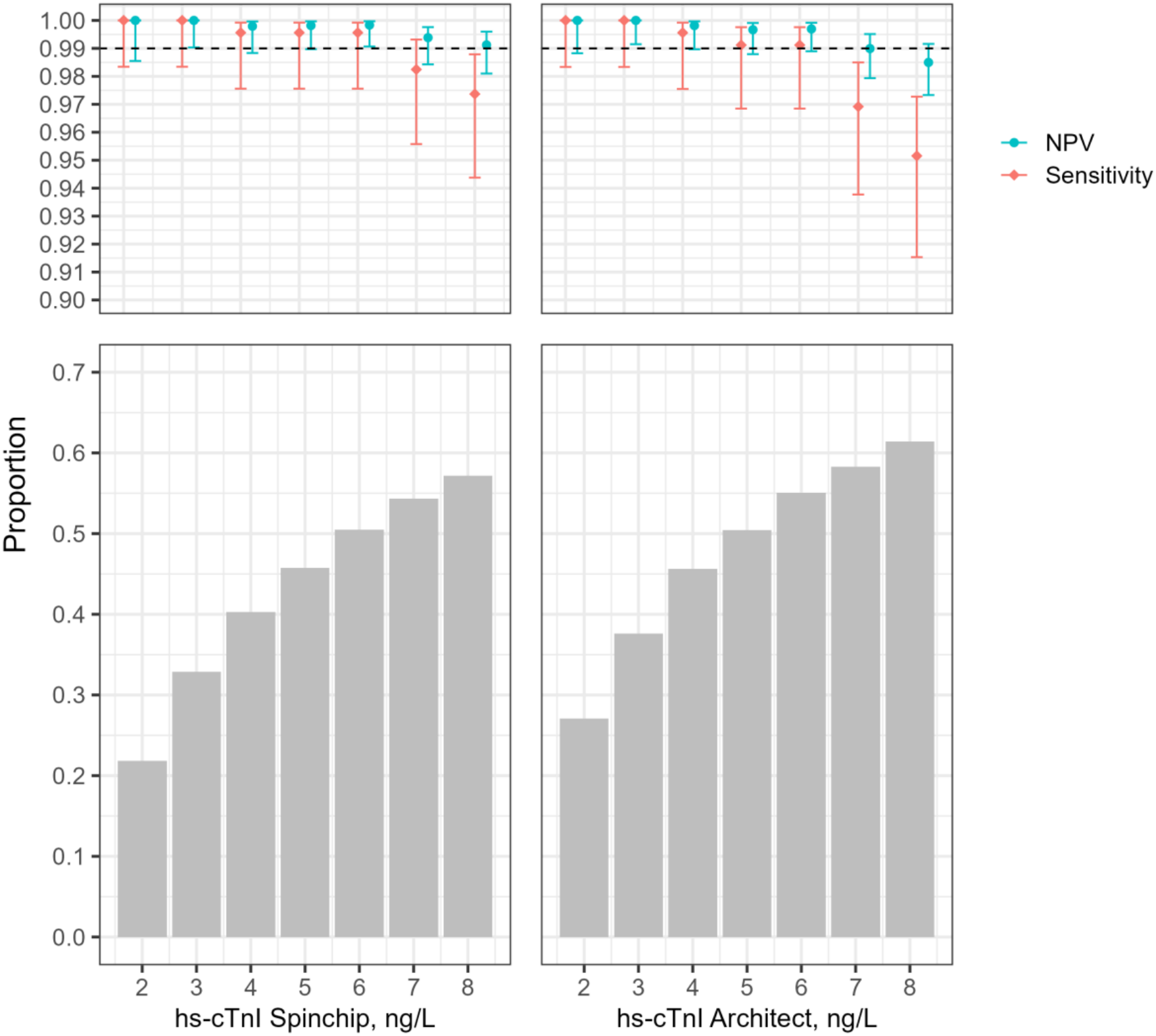
Performance of single-cutoff rule-out of NSTEMI. Sensitivity, negative predictive value, and cumulative proportion of patients ruled out according to a single-cutoff rule-out approach of NSTEMI using the updated hs-cTnI-SPINCHIP assay concentrations at ED presentation with comparison to hs-cTnI-Architect. This analysis included all patients (n=1,196), irrespective of chest pain onset and therefore also early presenters. Abbreviations: CI, confidence interval; NPV, negative predictive value; NSTEMI, non–ST-segment elevation myocardial infarction.

### Derivation and internal validation of the updated commercial hs-cTnI-SPINCHIP 0/1h-algorithm

Among 839 patients eligible for the derivation of the use-optimized cutoffs according to the concept of the ESC 0/1h-algorithm, patients were triaged toward direct rule-out of NSTEMI if they had an hs-cTnI-SPINCHIP concentration <5 ng/L at ED presentation and chest pain onset >3h. Furthermore, patients were triaged toward rule-out of NSTEMI if the hs-cTnI-SPINCHIP concentration at ED presentation was <6 ng/L in conjunction with a 0/1h delta of <4 ng/L (irrespective of chest pain onset). Patients were triaged toward rule-in of NSTEMI if the hs-cTnI-SPINCHIP concentration at presentation was ≥55 ng/L or the 0/1h delta was ≥15 ng/L.

Using these cutoffs, 420 (50.1%) of 839 patients were triaged toward rule-out of NSTEMI with a sensitivity and NPV of 100% (95% CI: 97.8–100) and 100% (95% CI: 99.1–100), respectively (**Figure 5A**). Triage toward direct rule-out of NSTEMI was possible in 254 (30.3%) of 839 patients with a sensitivity and NPV of 100% (95% CI: 97.8–100) and 100% (95% CI: 98.5–100). A total of 191 (22.8%) of 839 patients were ruled in with a specificity and PPV of 92.8% (95% CI: 90.6–94.5) and 74.9% (95% CI: 68.3–80.5), respectively. Triage within 1h was possible in 611 (72.8%) patients, leaving 228 (27.2%) of 839 patients in the observe zone. The prevalence of NSTEMI in the observe zone was 30 (13.2%) of 228. The optimism-corrected (bootstrap internal validation) diagnostic performance for rule-out and rule-in was high and comparable with the apparent (derivation) diagnostic performance (sensitivity 99.8% and NPV 99.9% for rule-out; specificity 92.2% and PPV 74.5% for rule-in).

**Figure 5.**
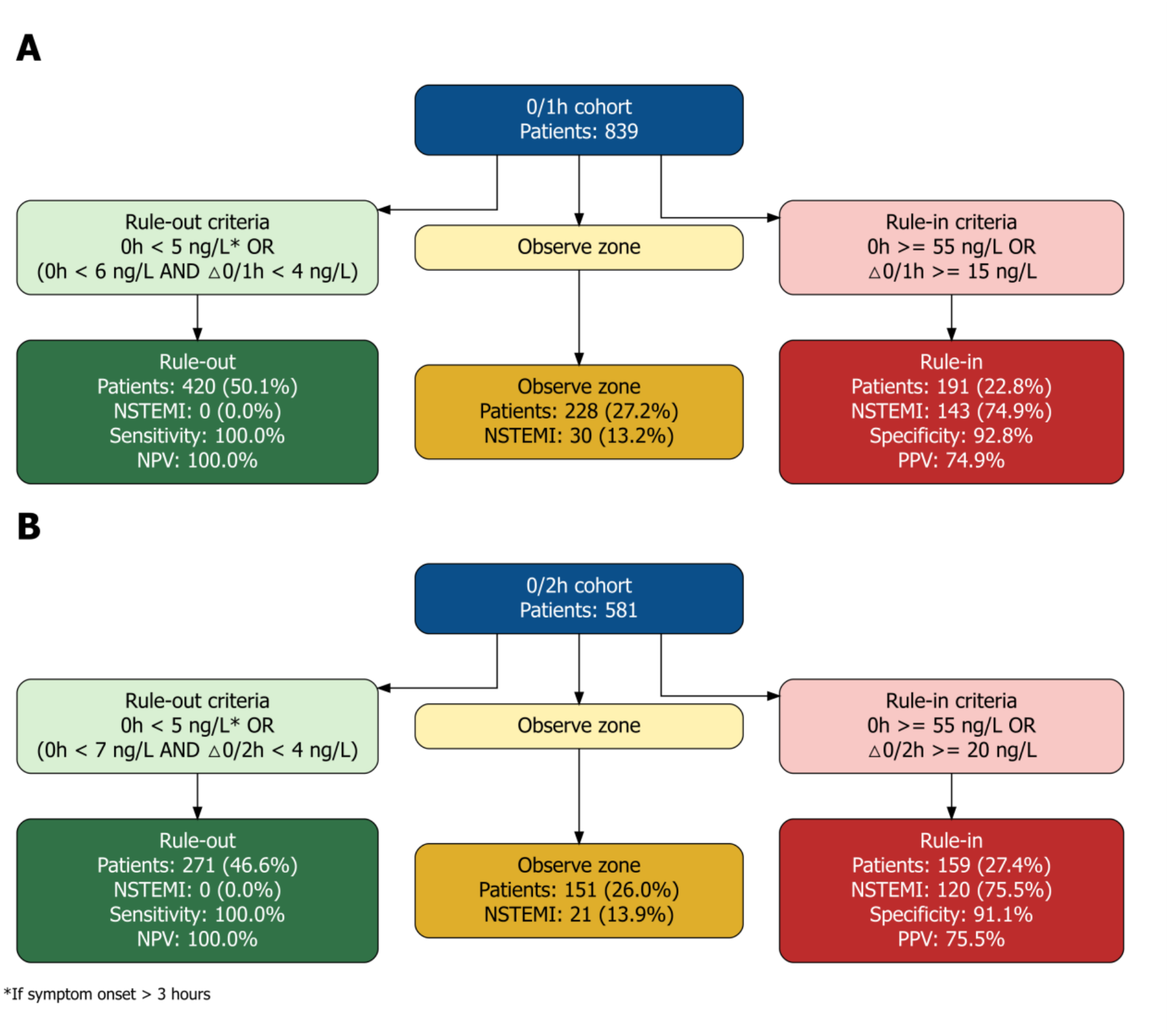
Performance of the derived hs-cTnI-SPINCHIP 0/1h- and 0/2h-algorithms. Performance of (A) the newly derived 0/1h-algorithm and (B) the newly derived 0/2h-algorithm triaging patients with suspected NSTEMI into rule-out, observe zone, and rule-in. *Chest pain onset >3h. Abbreviations: NPV, negative predictive value; NSTEMI, non–ST-segment elevation myocardial infarction; PPV, positive predictive value.

### Derivation and internal validation of the updated commercial hs-cTnI-SPINCHIP 0/2h-algorithm

Among 581 patients eligible for the derivation of the use-optimized cutoffs according to the concept of the ESC 0/2h-algorithm, patients were triaged toward direct rule-out of NSTEMI if they had an hs-cTnI-SPINCHIP concentration <5 ng/L at ED presentation and chest pain onset >3h. Furthermore, patients were triaged toward rule-out of NSTEMI if the hs-cTnI-SPINCHIP concentration at ED presentation was <7 ng/L in conjunction with a 0/2h delta of <4 ng/L (irrespective of chest pain onset). Patients were triaged toward rule-in of NSTEMI if the hs-cTnI-SPINCHIP concentration at presentation was ≥55 ng/L or the 0/2h delta was ≥20 ng/L.

Using these cutoffs, 271 (46.6%) of 581 patients were triaged toward rule-out of NSTEMI with a sensitivity and NPV of 100% (95% CI: 97.3–100) and 100% (95% CI: 98.6–100), respectively (**Figure 5B**). Triage toward direct rule-out of NSTEMI was possible in 126 (21.7%) of 581 patients with a sensitivity and NPV of 100% (95% CI: 97.3–100) and 100% (95% CI: 97.0–100). A total of 159 (27.4%) of 581 patients were ruled in with a specificity and PPV of 91.1% (95% CI: 88.1–93.4) and 75.5% (95% CI: 68.2–81.5), respectively. Triage within 2h was possible in 430 (74.0%) patients, leaving 151 (26.0%) of 581 patients in the observe zone. The prevalence of NSTEMI in the observe zone was 21 (13.9%) of 151. The optimism-corrected diagnostic performance was comparable with the apparent diagnostic performance (sensitivity 99.8% and NPV 99.9% for rule-out; specificity 91.1% and PPV 74.5% for rule-in).

In 529 patients with available 1h and 2h samples, the 0/1h- and 0/2h-algorithms both achieved a sensitivity of 100% (95% CI: 97.2–100) and an NPV of 100% (95% CI: 98.3–100 and 98.4–100, respectively), while the 0/2h-algorithm triaged a slightly higher proportion of patients toward rule-out (240 [45.4%] vs 223 [42.2%]). Rule-in was possible in 149 (28.2%) and 150 (28.4%) patients with a PPV of 73.8% (95% CI: 66.2–80.2) and 74.7% (95% CI: 67.2–81.0), respectively (**Figure S4**).

### Prognostic performance of the updated commercial hs-cTnI-SPINCHIP 0/1h- and 0/2h-algorithms

Among 798 patients included in the prognostic analysis of the 0/1h-algorithm, 99 (12.4%) died within 5 years. The 5-year cumulative mortality rates were 4.7% in the rule-out, 18.2% in the observe zone, and 26.7% in the rule-in group (log-rank P<0.001) (**Figure S5A**). The 5-year cumulative incidence of cardiovascular death or MI was 4.4% (95% CI: 2.7–6.8) in the rule-out, 15% (95% CI: 10–20) in the observe zone, and 23% (95% CI: 17–30) in the rule-in group (Gray’s test, P<0.001) (**Figure S6A**). Findings were similar for the 0/2h-algorithm (5-year mortality 6.1%, 18.3%, and 29.1%; cardiovascular death or MI 4.9%, 14%, and 24%) (**Figures S5B and S6B**).

## Discussion

In this large, diagnostic, multicenter study, we characterized the diagnostic performance of the updated commercially available CE-marked SPINCHIP hs-cTnI POC assay, assessed its agreement with the precommercial assay, and derived use-optimized cutoffs meeting predefined performance criteria according to the concept of the ESC 0/1h- and 0/2h-algorithms. We report six major findings.

**First**, the updated commercial hs-cTnI-SPINCHIP measured systematically lower concentrations than the precommercial assay, with a mean relative difference of −11.8%, an absolute difference of −0.8 ng/L. **Second**, the discrimination of the updated commercial hs-cTnI-SPINCHIP concentrations at ED presentation for the diagnosis of NSTEMI was very high (AUC 0.938) and comparable to the precommercial assay (0.937) and the well-validated central laboratory assay hs-cTnI-Architect (0.933). **Third**, irrespective of chest pain onset, a single cutoff <3 ng/L ruled out 32.9% of patients with a sensitivity and NPV of both 100%. **Fourth**, using newly derived assay-specific cutoffs within the ESC 0/1h-algorithm, 50.1% of patients were triaged toward rule-out of NSTEMI with a sensitivity and NPV of both 100%, and 22.8% toward rule-in with a PPV of 74.9%. These findings were confirmed in the bootstrap internal validation. **Fifth**, the 0/2h-algorithm showed similar performance, with a sensitivity and NPV of both 100%, and both algorithms performed similarly when applied to the same patients. **Sixth**, the risk of 5-year all-cause death and of cardiovascular death or MI differed markedly according to the triage provided by the hs-cTnI-SPINCHIP algorithms, with a 5-year mortality of 4.7% in patients triaged toward rule-out by the 0/1h-algorithm.

These findings corroborate and extend the analytical characterization of the updated commercial hs-cTnI-SPINCHIP assay and the analytical and clinical characterization of its precommercial version.^16,18^ Accelerated diagnostic algorithms are assay-specific, and their cutoffs depend on the calibration of the assay.^15,23^ The systematically lower concentrations measured with the updated commercial assay explain why the newly derived assay-specific cutoffs are lower than those of the precommercial version.^16^ Overall, the performance of the 0/1h-pathway using the updated commercial hs-cTnI-SPINCHIP assay was comparable to the performance of the 0/1h-pathway using hs-cTnI-PATHFAST and hs-cTnI-Triage-True.^11,12,14,16^ Similarly, the single-cutoff performance, irrespective of chest pain onset, compares favorably with that reported for the POC hs-cTnI-Atellica-VTLi.^13^ A meta-analysis from 2026 indicated that new POC hs-cTn assays can achieve diagnostic performance approaching that of established central laboratory assays when embedded in accelerated diagnostic algorithms.^30^ Future studies are warranted to test these POC assays in head-to-head comparison and large implementation studies.

In the ICare-FASTER trial conducted at six EDs in New Zealand, implementation of an accelerated diagnostic pathway using a POC hs-cTnI assay reduced ED length of stay by 47 minutes (329 vs 376 minutes) without increasing the rate of MI or cardiac death within 30 days.^10^ In contrast, in a single-center randomized controlled trial (RCT) in Norway that had already used the 0/1h-pathway as their standard of care, implementation of POC did not further reduce the ED length of stay.^31^ These findings suggest that the operational benefit of POC testing is context dependent and should be evaluated prospectively after implementation of SPINCHIP algorithms.

Some limitations merit consideration. First, patients in cardiogenic shock and patients with end-stage renal disease on chronic dialysis were excluded from this study. Accordingly, the performance of the updated commercial hs-cTnI-SPINCHIP and the use-optimized cutoffs derived here may not apply to these very high-risk patients. Second, this study enrolled patients presenting to the ED with acute chest discomfort. Based on the influence of pretest probability on the PPV, further studies are required to evaluate the performance of the derived cutoffs in settings with higher (e.g., coronary care unit) or lower (e.g., general practitioner) pretest probability. Third, like in all other prospective diagnostic studies, not all enrolled patients had study blood samples obtained at 1h or 2h, most often due to diagnostic procedures performed at this time point or early discharge; these samples are therefore unlikely to be missing at random. Consequently, the 0/1h and 0/2h derivation cohorts may differ systematically from the complete diagnostic cohort. Fourth, notwithstanding that we used a very rigorous methodology to adjudicate the final diagnoses, we may still have misclassified a small number of patients with MI. Fifth, the performance of the derived algorithms was confirmed in internal bootstrap validation; however, external validation in an independent cohort is still required.

## Conclusions

The updated, commercially available, CE-marked SPINCHIP hs-cTnI POC assay demonstrated high diagnostic discrimination for NSTEMI, comparable to the precommercial assay and the central laboratory hs-cTnI-Architect assay. Newly derived assay-specific cutoffs for the use-optimized 0/1h- and 0/2h-algorithms enabled rule-out of NSTEMI with very high sensitivity and NPV and rule-in with high specificity and PPV, with only one quarter of patients remaining in the observe zone, and provided appropriate prognostic stratification. External validation of these cutoffs in an independent cohort is warranted.

## Funding

This study was sponsored by SPINCHIP Diagnostics (now bioMérieux Norge); bioMérieux SA is the legal manufacturer, the sponsor held no influence on the study design. The APACE study was supported by research grants from the Swiss National Science Foundation, the Swiss Heart Foundation, the University Hospital Basel, the University of Basel, Abbott, Beckman Coulter, BRAHMS, Idorsia, LSI Medience Corporation, Medical-AI, Mindray, Ortho Clinical Diagnostics, Quidel, Roche, Siemens, Singulex, and SPINCHIP Diagnostics.

## Conflict of Interest

We disclose that Dr. Durak received research grants from the Swiss Heart Foundation (FF25099, FF26069). Dr. Lopez-Ayala has received research grants from the Swiss Heart Foundation (FF20079, FF21103 and FF24149), speaker honoraria from Roche Diagnostics and Polymedco, and consulting fees from bioMérieux for scientific and statistical expertise within the past 36 months. Dr. Koechlin received a research grant from the Swiss Heart Foundation, the University of Basel, the Swiss Academy of Medical Sciences and the Gottfried and Julia Bangerter-Rhyner Foundation, as well as the “Freiwillige Akademische Gesellschaft Basel” and speaker honoraria from Dr Risch, Polymedco, Roche Diagnostics, Abbott and Siemens. Dr. Boeddinghaus is supported by an Edinburgh Doctoral College Scholarship and research grants from the University of Basel, the University Hospital of Basel, the Division of Internal Medicine, the Swiss Academy of Medical Sciences, the Gottfried and Julia Bangerter-Rhyner Foundation, the Swiss National Science Foundation, the Swiss Heart Foundation, and has received honoraria from Siemens, Roche Diagnostics, Ortho Clinical Diagnostics, Quidel Corporation, and Beckman Coulter, and travel support from Medtronic and Vascularmedical, all outside the submitted work. Dr. Bima received a research grant by the Swiss Heart Foundation (FF23062), and received consulting fees from Aurevia, all outside the submitted work. Dr. Mahfoud has been supported by Deutsche Forschungsgemeinschaft, Deutsche Herzstiftung, European Union (IHI Call), Freiwillige Akademische Gesellschaft Basel, Schweizer Herzstiftung, and Schweizerischer Nationalfonds. FM’s previous institution, Saarland University, received scientific support from Ablative Solutions, Medtronic, and ReCor Medical. Until May, 2024, FM has received speaker honoraria or consulting fees from Ablative Solutions, AstraZeneca, Inari, Medtronic, Merck, Novartis, Philips, and ReCor Medical. Dr. Mueller has received research support from the Swiss National Science Foundation, the Swiss Heart Foundation, the University Hospital Basel, the University of Basel, Abbott, Astra Zeneca, Beckman Coulter, Brahms, Idorsia, Novartis, LSI Medience Corporation, Medical AI, Mindray, Ortho Clinical Diagnostics, Quidel, Roche, Siemens, Singulex, Sphingotec, and SpinChip Diagnostics, as well as speaker honoraria/consulting honoraria from Abbott, Amgen, Astra Zeneca, Bayer, Boehringer Ingelheim, BMS, Idorsia, Novartis, Osler, Roche, Sanofi, Singulex, and SpinChip Diagnostics, all paid to the institution. Birgitte Booij, Marianne Nordlund Broughton, and Didier Poirault, Pierre-Géraud Claret are employees of the study sponsor, bioMérieux SA/Norge. All other authors declare that they have no conflict of interest with this study.

## Authorship

All authors had access to the data and a role in writing this manuscript.

## Acknowledgments

We are indebted to the patients who participated in the study and to the emergency department staff as well as the laboratory technicians of all participating sites for their most valuable efforts. The authors would like to thank Devin S. Gary, PhD for his assistance with manuscript preparation and submission.

## Data Availability

Because of the sensitive nature of the patient-level data collected in the APACE study and the restrictions of the informed consent and local ethics approvals, the data cannot be shared publicly and are available upon reasonable request to the corresponding author.

## Supplemental Material

Tables S1–S4

Figures S1–S6

## Collaborators

Additional APACE investigators^#^ and Collaborators to be listed in Pubmed:

Thomas Nestelberger, MD^a^; Desiree Wussler, MD^a^; Danielle M. Gualandro, MD PhD^a^; Emel Kaplan, MD, PhD^a^; Arnaud Champetier, PhDc^a^; Tzu-Ying Tsao, PhDc^a^; Julia Reinhardt, PhD^a^; Kathrin Meissner^a^; Katharina Rentsch, PhD^a^; Ksenia Slankamenac, MD, PhD^b^; Beatriz López, MD^c,d^; Gemma Martinez-Nadal^c,d^; Esther Rodriguez Adrada, MD^c,e^; Arnold von Eckardstein, MD^f^; Damian Kawecki, MD^c,g^; Piotr Muzyk, MD^c,g^; Nicolas Geigy, MD^h^; Stephan Steuer, MD^i^, Andreas Buser, MD^j^

^a^Cardiovascular Research Institute Basel (CRIB) and Department of Cardiology, University Hospital Basel, University of Basel, Switzerland.

^b^Emergency Department, University Hospital Zürich, University of Zürich; Switzerland.

^c^GREAT network; Rome, Italy.

^d^Emergency Department, Hospital Clinic, Barcelona, Catalonia, Spain.

^e^Servicio de Urgencias, Hospital Clínico San Carlos, Madrid, Spain.

^f^Department of Laboratory Medicine, University Hospital Zurich, Switzerland.

^g^2nd Department of Cardiology, School of Medicine with the Division of Dentistry in Zabrze, Medical University of Katowice, Poland.

^h^Emergency Department, Kantonsspital Basel-Land, Switzerland.

^i^Emergency Department, Claraspital Basel, Switzerland.

^j^Blood Transfusion Centre, Swiss Red Cross, Basel, Switzerland and Department of Hematology, University Hospital Basel, Switzerland

## Declaration of Generative AI and AI-Assisted Technologies in the Writing Process

During the preparation of this work, the authors used Claude (Opus 5.5, Anthropic) in November and December 2026 for supervised revision of spelling, grammar, and sentence structure. After using this tool, the authors reviewed and edited the content as needed and take full responsibility for the content of the publication.

## Nonstandard Abbreviations and Acronyms

APACE: Advantageous Predictors of Acute Coronary Syndromes Evaluation
AUC: Area under the receiver operating characteristic curve
CE: Conformité Européenne
CI: Confidence interval
CV: Coefficient of variation
ED: Emergency department
ESC: European Society of Cardiology
H: Hours
hs-cTn: High-sensitivity cardiac troponin
hs-cTnI: High-sensitivity cardiac troponin I
hs-cTnT: High-sensitivity cardiac troponin T
hs-cTnI-SPINCHIP: High-sensitivity cardiac troponin I point-of-care assay (SPINCHIP, bioMérieux)
MI: Myocardial infarction
NPV: Negative predictive value
NSTEMI: Non-ST-segment elevation myocardial infarction POC Point-of-care
PPV: Positive predictive value
Q1–Q3: 25th–75th percentiles
ROC: Receiver operating characteristics
STARD: Standards for Reporting of Diagnostic Accuracy Studies
STEMI: ST-segment elevation myocardial infarction
TRIPOD: Transparent Reporting of a multivariable prediction model for Individual Prognosis Or Diagnosis

## Notes

### Author Declarations

The study was performed in accordance with the Declaration of Helsinki. Ethical approval for this work was given by the following ethics committees: Ethikkommission Nordwest- und Zentralschweiz (EKNZ; Reg.-Nr. 280/05) for University Hospital Basel, Kantonsspital Baselland (Bruderholz and Liestal) and Klinik St. Anna, Luzern; Kantonale Ethikkommission Zurich (Reg.-Nr. 2014/0541) for University Hospital Zurich and Spital Limmattal, Schlieren; Kantonale Ethikkommission Aargau (Reg.-Nr. 2007/047) for Kantonsspital Olten; Ethics Committee of the University Hospital Brno (Fakultni nemocnice Brno; approval dated 22.10.2014) for Masaryk University Brno / University Hospital Brno; Comitato Etico Aziendale A.O. Universitaria San Martino Genova (Reg.-Nr. 55/11) for IRCCS Ospedale Policlinico San Martino, Genova; Bioethics Committee of the Medical University of Silesia in Katowice (Komisja Bioetyczna Slaskiego Uniwersytetu Medycznego w Katowicach; Reg.-Nr. KNW/0022/KB1/4/I/15) for the Medical University of Silesia, Zabrze; Comite Etico de Investigacion Clinica (CEIC) Hospital Clinic de Barcelona (Reg.-Nr. 2012/8022) for Hospital Clinic de Barcelona; Comite Etico de Investigacion Clinica Parc de Salut MAR (Reg.-Nr. 2008/3274/I) for Hospital del Mar, Barcelona; and Comite Etico de Investigacion Clinica Hospital Clinico San Carlos (Reg.-Nr. 8.2/15) for Hospital Clinico San Carlos, Madrid. Written informed consent was obtained from all patients.

## References

1. Dawson LP, Smith K, Cullen L, Nehme Z, Lefkovits J, Taylor AJ, Stub D. Care Models for Acute Chest Pain That Improve Outcomes and Efficiency: JACC State-of-the-Art Review. J. Am. Coll. Cardiol. [Internet]. 2022;79:2333–2348. Available from: https://www.sciencedirect.com/science/article/pii/S0735109722047477

2. Neumann JT, Twerenbold R, Ojeda F, Sörensen NA, Chapman AR, Shah AS V, Anand A, Boeddinghaus J, Nestelberger T, Badertscher P, et al. Application of High-Sensitivity Troponin in Suspected Myocardial Infarction. N. Engl. J. Med. 2019;380:2529–2540.

3. Reichlin T, Hochholzer W, Bassetti S, Steuer S, Stelzig C, Hartwiger S, Biedert S, Schaub N, Buerge C, Potocki M, et al. Early diagnosis of myocardial infarction with sensitive cardiac troponin assays. N. Engl. J. Med. 2009;361:858–867.

4. Lopez-Ayala P, Boeddinghaus J, Koechlin L, Nestelberger T, Mueller C. Early Rule-Out Strategies in the Emergency Department Utilizing High-Sensitivity Cardiac Troponin Assays. Clin. Chem. [Internet]. 2021;67:114–123. Available from: 10.1093/clinchem/hvaa226

5. Chew DP, Lambrakis K, Blyth A, Seshadri A, Edmonds MJR, Briffa T, Cullen LA, Quinn S, Karnon J, Chuang A, et al. A Randomized Trial of a 1-Hour Troponin T Protocol in Suspected Acute Coronary Syndromes: The Rapid Assessment of Possible Acute Coronary Syndrome in the Emergency Department With High-Sensitivity Troponin T Study (RAPID-TnT). Circulation. 2019;140:1543–1556.

6. Stoyanov KM, Hund H, Biener M, Gandowitz J, Riedle C, Löhr J, Mueller-Hennessen M, Vafaie M, Katus HA, Giannitsis E. RAPID-CPU: a prospective study on implementation of the ESC 0/1-hour algorithm and safety of discharge after rule-out of myocardial infarction. Eur. Hear. journal. Acute Cardiovasc. care. 2020;9:39–51.

7. Twerenbold R, Costabel JP, Nestelberger T, Campos R, Wussler D, Arbucci R, Cortes M, Boeddinghaus J, Baumgartner B, Nickel CH, et al. Outcome of Applying the ESC 0/1-hour Algorithm in Patients With Suspected Myocardial Infarction. J. Am. Coll. Cardiol. [Internet]. 2019;74:483–494. Available from: https://www.sciencedirect.com/science/article/pii/S0735109719353811

8. Boeddinghaus J, Bima P, Crisanti L, Keller DI, Slankamenac K, Christ M, Schuetz P, Wiencierz A, Strebel I, Reinhardt J, et al. Safety and efficacy of the 0/1 h pathway for myocardial infarction in the emergency department: an international, pragmatic, stepped-wedge, cluster-randomised, controlled trial. Lancet (London, England). 2026;408:1941–1952.

9. Boeddinghaus J, Kunz M, Lopez-Ayala P, Khand A, Inoue K, Hatherley J, Miller J, Lambrakis K, Emakhu J, Cook B, et al. Performance of 0/1 h versus 0/3 h pathways in patients with suspected myocardial infarction: a systematic review and individual participant data meta-analysis of randomised controlled trials. Lancet (London, England). 2026;408:1953–1968.

10. Than M, Pickering JW, Joyce LR, Buchan V, Florkowski CM, Mills NL, Hamill L, Prystowsky J, Harger S, Reed M, et al. ICare-FASTER (Improving Care by Faster Risk Stratification Through Use of High-Sensitivity Point-of-Care Troponin in Patients Presenting With Possible Acute Coronary Syndrome in the Emergency Department): A Stepped-Wedge Cluster-Randomized Trial. Circulation [Internet]. 2026;154:2339–2350. Available from: 10.1161/CIRCULATIONAHA.126.080866

11. Boeddinghaus J, Nestelberger T, Koechlin L, Wussler D, Lopez-Ayala P, Walter JE, Troester V, Ratmann PD, Seidel F, Zimmermann T, et al. Early Diagnosis of Myocardial Infarction With Point-of-Care High-Sensitivity Cardiac Troponin I. J. Am. Coll. Cardiol. [Internet]. 2020;75:1111–1124. Available from: https://www.sciencedirect.com/science/article/pii/S0735109720302527

12. Sörensen NA, Neumann JT, Ojeda F, Giannitsis E, Spanuth E, Blankenberg S, Westermann D, Zeller T. Diagnostic Evaluation of a High-Sensitivity Troponin I Point-of-Care Assay. Clin. Chem. 2019;65:1592–1601.

13. Apple FS, Smith SW, Greenslade JH, Sandoval Y, Parsonage W, Ranasinghe I, Gaikwad N, Schulz K, Stephensen L, Schmidt CW, et al. Single High-Sensitivity Point-of-Care Whole-Blood Cardiac Troponin I Measurement to Rule Out Acute Myocardial Infarction at Low Risk. Circulation. 2022;146:1918–1929.

14. Koechlin L, Boeddinghaus J, Lopez-Ayala P, Wildi K, Nestelberger T, Wussler D, Guzman Tacla CA, Holder T, Muench-Gerber T, Glaeser J, et al. External validation of the 0/1h-algorithm and derivation of a 0/2h-algorithm using a new point-of-care Hs-cTnI assay. Am. Heart J. 2024;268:104–113.

15. Wu AHB, Christenson RH, Greene DN, Jaffe AS, Kavsak PA, Ordonez-Llanos J, Apple FS. Clinical Laboratory Practice Recommendations for the Use of Cardiac Troponin in Acute Coronary Syndrome: Expert Opinion from the Academy of the American Association for Clinical Chemistry and the Task Force on Clinical Applications of Cardiac Bio-Markers. Clin. Chem. 2018;64:645–655.

16. Koechlin L, Boeddinghaus J, Lopez-Ayala P, Reber C, Nestelberger T, Wildi K, Spagnuolo CC, Strebel I, Glaeser J, Bima P, et al. Clinical and Analytical Performance of a Novel Point-of-Care High-Sensitivity Cardiac Troponin I Assay. J. Am. Coll. Cardiol. 2024;84:726–740.

17. Koechlin L, Lopez-Ayala P, Boeddinghaus J, Sigg N, Durak K, Nestelberger T, Wildi K, Strebel I, Bima P, Crisanti L, et al. A 0/2-hour algorithm using a novel point-of-care high-sensitivity cardiac troponin I assay for suspected myocardial infarction. Am. Heart J. [Internet]. 2026;107625. Available from: 10.1016/j.ahj.2026.107625

18. MacKenzie J, Aakre KM, Paus D, Broughton MN, Storvold GL, Olberg A, Stenmark S, Booij BB, Scott S, Michel-Busseret S, et al. Analytical Performance and 99th Percentile Upper Reference Limit of the Novel SPINCHIP High-Sensitivity Cardiac Troponin I Point-of-Care Assay. medRxiv [Internet]. 2026;2026.07.17.26357157. Available from: http://medrxiv.org/content/early/2026/07/20/2026.07.17.26357157.abstract

19. Lopez-Ayala P, Boeddinghaus J, Koechlin L, Bima P, Glaeser J, Spagnuolo CC, Crisanti L, Miro O, Martín-Sánchez FJ, Christ M, et al. Incremental Value of Cardiac Myosin-Binding Protein C for the Early Diagnosis of Acute Myocardial Infarction. JACC [Internet]. 2025;86:2616–2632. Available from: https://www.sciencedirect.com/science/article/pii/S0735109725077678

20. Koechlin L, Lopez-Ayala P, Thurston AJF, Tew YY, O’Brien R, Gray A, Bima P, Kaplan E, Miró Ò, Christ M, et al. High-Sensitivity Cardiac Troponin T-gen6 Assay in Suspected Myocardial Infarction: Diagnostic Accuracy, Cutoffs, and Clinical Implications. J. Am. Coll. Cardiol. 2026;87:2236–2257.

21. Bossuyt PM, Reitsma JB, Bruns DE, Gatsonis CA, Glasziou PP, Irwig L, Lijmer JG, Moher D, Rennie D, de Vet HCW, et al. STARD 2015: An Updated List of Essential Items for Reporting Diagnostic Accuracy Studies. Clin. Chem. 2015;61:1446–1452.

22. Thygesen K, Alpert JS, Jaffe AS, Chaitman BR, Bax JJ, Morrow DA, White HD. Fourth Universal Definition of Myocardial Infarction (2018). J. Am. Coll. Cardiol. 2018;72:2231–2264.

23. Byrne RA, Rossello X, Coughlan JJ, Barbato E, Berry C, Chieffo A, Claeys MJ, Dan G-A, Dweck MR, Galbraith M, et al. 2023 ESC Guidelines for the management of acute coronary syndromes: Developed by the task force on the management of acute coronary syndromes of the European Society of Cardiology (ESC). Eur. Heart J. [Internet]. 2023;44:3720–3826. Available from: 10.1093/eurheartj/ehad191

24. Bima P, Lopez-Ayala P, Koechlin L, Boeddinghaus J, Durak K, Champetier A, Jackl L, Kaplan E, Crisanti L, Gualandro DM, et al. Validation of hs-cTnI-Alinity in the early diagnosis of acute myocardial infarction. Clin. Chem. Lab. Med. [Internet]. 2026;Available from: 10.1515/cclm-2026-0959

25. Collins GS, Moons KGM, Dhiman P, Riley RD, Beam AL, Van Calster B, Ghassemi M, Liu X, Reitsma JB, van Smeden M, et al. TRIPOD+AI statement: updated guidance for reporting clinical prediction models that use regression or machine learning methods. BMJ [Internet]. 2024;385. Available from: https://www.bmj.com/content/385/bmj-2023-078378

26. Lopez-Ayala P, Nestelberger T, Boeddinghaus J, Koechlin L, Ratmann PD, Strebel I, Gehrke J, Meier S, Walter J, Rubini Gimenez M, et al. Novel Criteria for the Observe-Zone of the ESC 0/1h-hs-cTnT Algorithm. Circulation. 2021;144:773–787.

27. DeLong ER, DeLong DM, Clarke-Pearson DL. Comparing the areas under two or more correlated receiver operating characteristic curves: a nonparametric approach. Biometrics. 1988;44:837–845.

28. Austin PC, Lee DS, Fine JP. Introduction to the Analysis of Survival Data in the Presence of Competing Risks. Circulation. 2016;133:601–609.

29. R Core Team A Language and Environment for Statistical Computing. 2017. [(accessed on 10 October 2024)]. Available online: https://www.R-project.org/.

30. Capodifoglio S, De Iuliis V. Diagnostic accuracy of point-of-care high-sensitivity troponin algorithms for emergency department rule-out and rule-in of acute myocardial infarction: a systematic review and meta-analysis. Emerg. Med. J. [Internet]. 2026;43:713–721. Available from: http://emj.bmj.com/content/43/11/713.abstract

31. Thulin VIL, Jordalen SMF, Myrmel GMS, Lekven OC, Krishnapillai J, Steiro OT, Body R, Collinson P, Apple FS, Cullen L, et al. Effectiveness of Point-of-Care High-Sensitivity Troponin Testing in the Emergency Department: A Randomized Controlled Trial. Ann. Emerg. Med. 2025;86:124–135.

