## Supplemental for "Derivation of 0/1-Hour and 0/2-Hour Algorithms for the Updated SPINCHIP Point-of-Care High-Sensitivity Cardiac Troponin I Assay"

### Supplemental Material

#### Supplementary Tables



- Supplementary Table 1 – STARD 2015 checklist
- Supplementary Table 2 – R packages used for statistical analyses
- Supplementary Table 3 – Agreement between the updated and the original hs-cTnI-SPINCHIP assay at ED presentation
- Supplementary Table 4 – Diagnostic discrimination for NSTEMI at ED presentation in predefined subgroups



#### Supplementary Figure Legends

#### Supplementary Figures



- Supplementary Figure 1 – Patient flow chart
- Supplementary Figure 2 – Diagnostic discrimination for NSTEMI in predefined subgroups
- Supplementary Figure 3 – Performance of single-cutoff rule-out of NSTEMI in non-early presenters
- Supplementary Figure 4 – Performance of the 0/1h- and 0/2h-algorithms in patients with available 1h and 2h samples
- Supplementary Figure 5 – Five-year all-cause death according to the triage of the hs-cTnI-SPINCHIP algorithms
- Supplementary Figure 6 – Five-year cardiovascular death or MI according to the triage of the hs-cTnI-SPINCHIP algorithms

### Supplementary Table 1 – STARD 2015 checklist

| **Section & Topic** | **No** | **Item** | Reported on page # |
|---|---|---|---|
| **TITLE OR ABSTRACT** | | | |
| | 1 | Identification as a study of diagnostic accuracy using at least one measure of accuracy (such as sensitivity, specificity, predictive values, or AUC) | p. 1 (Title); p. 4 (Abstract – measures of accuracy: AUC, sensitivity, NPV, specificity, PPV) |
| **ABSTRACT** | | | |
| | 2 | Structured summary of study design, methods, results, and conclusions (for specific guidance, see STARD for Abstracts) | p. 4 (Abstract) |
| **INTRODUCTION** | | | |
| | 3 | Scientific and clinical background, including the intended use and clinical role of the index test | pp. 6–7 (Introduction) |
| | 4 | Study objectives and hypotheses | pp. 6–7 (Introduction, last paragraph – aims I–III) |
| **METHODS** | | | |
| Study design | 5 | Whether data collection was planned before the index test and reference standard were performed (prospective study) or after (retrospective study) | p. 8 (Methods – Study design and population) |
| Participants | 6 | Eligibility criteria | p. 8 (Methods – Study design and population) |
| | 7 | On what basis potentially eligible participants were identified (such as symptoms, results from previous tests, inclusion in registry) | p. 8 (Methods – Study design and population) |
| | 8 | Where and when potentially eligible participants were identified (setting, location and dates) | p. 8 (Methods – Study design and population) |
| | 9 | Whether participants formed a consecutive, random or convenience series | p. 8 (Methods – Study design and population) |
| Test methods | 10a | Index test, in sufficient detail to allow replication | pp. 9–10 (Methods – Blood samples and laboratory methods) |

| **Section & Topic** | **No** | **Item** | Reported on page # |
|---|---|---|---|
| | 10b | Reference standard, in sufficient detail to allow replication | p. 9 (Methods – Adjudication of the final diagnosis); p. 11 (Methods – Endpoints) |
| | 11 | Rationale for choosing the reference standard (if alternatives exist) | p. 9 (Methods – Adjudication of the final diagnosis) |
| | 12a | Definition of and rationale for test positivity cut-offs or result categories of the index test, distinguishing pre-specified from exploratory | pp. 11–12 (Methods – Derivation and internal validation of the ESC 0/1h- and ESC 0/2h-algorithm) |
| | 12b | Definition of and rationale for test positivity cut-offs or result categories of the reference standard, distinguishing pre-specified from exploratory | p. 9 (Methods – Adjudication of the final diagnosis); p. 11 (Methods – Endpoints) |
| | 13a | Whether clinical information and reference standard results were available to the performers/readers of the index test | p. 9 (Methods – Blood samples and laboratory methods: measurements in a core laboratory blinded to all clinical information) |
| | 13b | Whether clinical information and index test results were available to the assessors of the reference standard | p. 9 (Methods – Adjudication of the final diagnosis: adjudicators blinded to hs-cTnI-SPINCHIP concentrations) |
| Analysis | 14 | Methods for estimating or comparing measures of diagnostic accuracy | pp. 11–12 (Methods – Derivation and internal validation of the ESC 0/1h- and ESC 0/2h-algorithm); pp. 12–13 (Methods – Statistical analysis) |
| | 15 | How indeterminate index test or reference standard results were handled | Not applicable for the index test (quantitative result). Patients with an unclear final diagnosis and elevated hs-cTnI-Architect were excluded: p. 8 (Methods – Study design and population); Figure S1. Values outside the measuring range: pp. 12–13 (Methods – Statistical analysis) |

| **Section & Topic** | **No** | **Item** | Reported on page # |
| --- | --- | --- | --- |
| | 16 | How missing data on the index test and reference standard were handled | p. 8 (Methods – Study design and population); p. 14 (Results – Patient characteristics); Figure S1 |
| | 17 | Any analyses of variability in diagnostic accuracy, distinguishing pre-specified from exploratory | p. 12 (Methods – Statistical analysis: predefined subgroups); p. 13 (Methods – Statistical analysis: patients with 1h and 2h samples); Table S4; Figures S2–S4 |
| | 18 | Intended sample size and how it was determined | Not reported |
| **RESULTS** | | | |
| Participants | 19 | Flow of participants, using a diagram | p. 14 (Results – Patient characteristics); Figure S1 |
| | 20 | Baseline demographic and clinical characteristics of participants | p. 14 (Results – Patient characteristics); Table 1 (pp. 32–33) |
| | 21a | Distribution of severity of disease in those with the target condition | pp. 14–15 (Results – Adjudicated diagnoses and hs-cTnI-SPINCHIP concentrations at ED presentation); Figure 2 |
| | 21b | Distribution of alternative diagnoses in those without the target condition | pp. 14–15 (Results – Adjudicated diagnoses and hs-cTnI-SPINCHIP concentrations at ED presentation); Figure 2 |
| | 22 | Time interval and any clinical interventions between index test and reference standard | p. 9 (Methods – Adjudication of the final diagnosis; Blood samples and laboratory methods) |
| Test results | 23 | Cross tabulation of the index test results (or their distribution) by the results of the reference standard | pp. 16–18 (Results – Derivation and internal validation of the updated commercial hs-cTnI-SPINCHIP 0/1h- and 0/2h-algorithm); Figure 5; Figure S4 |

| **Section & Topic** | **No** | **Item** | Reported on page # |
|---|---|---|---|
| | 24 | Estimates of diagnostic accuracy and their precision (such as 95% confidence intervals) | pp. 15–18 (Results – Diagnostic discrimination at presentation for NSTEMI; Single-cutoff rule-out for NSTEMI; Derivation and internal validation of the 0/1h- and 0/2h-algorithm); Figures 3–5; Table S4; Figures S2–S4 |
| | 25 | Any adverse events from performing the index test or the reference standard | Not applicable (measurements performed in stored plasma samples) |
| **DISCUSSION** | | | |
| | 26 | Study limitations, including sources of potential bias, statistical uncertainty, and generalisability | pp. 20–21 (Discussion – limitations) |
| | 27 | Implications for practice, including the intended use and clinical role of the index test | pp. 19–20 (Discussion); p. 21 (Conclusions) |
| **OTHER INFORMATION** | | | |
| | 28 | Registration number and name of registry | p. 8 (Methods – Study design and population): ClinicalTrials.gov NCT00470587 |
| | 29 | Where the full study protocol can be accessed | p. 8 (Methods – Study design and population; study design described previously, references 16, 19, 20); p. 22 (Data Availability) |
| | 30 | Sources of funding and other support; role of funders | p. 1-2 (Funding); p. 2 (Conflict of Interest) |

**Supplementary Table 2 – R packages used for statistical analyses**

| Package | Version | Citation |
| --- | --- | --- |
| base | 4.4.3 | R Core Team (2025) |
| binom | 1.1.1.1 | Dorai-Raj (2022) |
| boot | 1.3.31 | A. C. Davison and D. V. Hinkley (1997); Angelo Canty and B. D. Ripley (2024) |
| DiagrammeR | 1.0.11 | Iannone and Roy (2024) |
| DiagrammeRsvg | 0.1 | Iannone (2016) |
| epiR | 2.0.81 | Stevenson and Sergeant (2025) |
| flextable | 0.9.7 | Gohel and Skintzos (2024) |
| forestploter | 1.1.3 | Dayimu (2025) |
| ggpubr | 0.6.0 | Kassambara (2023) |
| ggsurvfit | 1.1.0 | Sjoberg et al. (2024) |
| ggthemes | 7.0.0 | Arnold (2026) |
| glue | 1.8.0 | Hester and Bryan (2024) |
| gt | 1.0.0 | Iannone et al. (2025) |
| gtsummary | 2.1.0 | Sjoberg et al. (2021) |
| Hmisc | 5.2.3 | Harrell Jr (2025a) |
| knitr | 1.50 | Xie (2014); Xie (2015); Xie (2025) |
| labelled | 2.14.0 | Larmarange (2025) |
| mcr | 1.3.3.1 | Potapov et al. (2024) |
| officer | 0.6.8 | Gohel et al. (2025) |
| openxlsx | 4.2.8 | Schauberger and Walker (2025) |
| patchwork | 1.3.0 | Pedersen (2024) |
| pROC | 1.18.5 | Robin et al. (2011) |
| rms | 8.0.0 | Harrell Jr (2025b) |
| robslopes | 1.1.4 | Jakob (2023); Raymaekers (2025) |

| **Package** | **Version** | **Citation** |
|:---|:---:|:---:|
| rsvg | 2.6.2 | Ooms (2025a) |
| scales | 1.4.0 | Wickham et al. (2025) |
| survival | 3.8.3 | Terry M. Therneau and Patricia M. Grambsch (2000); Therneau (2024) |
| survminer | 0.5.0 | Kassambara et al. (2024) |
| tidycmprsk | 1.1.0 | Sjoberg and Fei (2024) |
| tidyverse | 2.0.0 | Wickham et al. (2019) |

### Supplementary Table 3 – Agreement between the updated/commercial and the original/precommercial hs-cTnI-SPINCHIP assay at ED presentation

| Range | n | Bias, ng/L (95% LoA) | Bias, % (95% LoA) | PB slope (95% CI) | PB intercept, ng/L (95% CI) |
| --- | --- | --- | --- | --- | --- |
| Whole range | 1178 | −4.1 (−275.1 to 266.9) | −11.8 (−58.4 to 34.8) | 0.944 (0.937–0.950) | −0.22 (−0.28 to −0.17) |
| Mean ≤55 ng/L | 930 | −0.84 (−6.16 to 4.48) | −13.2 (−63.1 to 36.6) | 0.949 (0.935–0.962) | −0.23 (−0.31 to −0.18) |
| Mean ≤95th percentile (≤1,639 ng/L) | 1119 | −6.9 (−76.2 to 62.4) | −12.4 (−59.5 to 34.7) | 0.938 (0.931–0.944) | −0.21 (−0.25 to −0.15) |

Differences are calculated as updated minus original hs-cTnI-SPINCHIP; ranges are defined by the mean of both assays. Only values ≥ limit of detection and ≤ upper end of the measuring range of the respective assay were included (1,178 of 1,252 patients). Abbreviations: LoA, limits of agreement; PB, Passing-Bablok.

### Supplementary Table 4 – Diagnostic discrimination for NSTEMI at ED presentation in predefined subgroups

| Subgroup | n | Updated/Commercial hs-cTnI-SPINCHIP | Original/Precommercial hs-cTnI-SPINCHIP | hs-cTnI-Architect |
|---|---|---|---|---|
| All patients | 1192 | 0.938 (0.923–0.952) | 0.937 (0.923–0.952) | 0.933 (0.918–0.947) |
| **Age** | | | | |
| <65 years | 679 | 0.951 (0.934–0.968) | 0.952 (0.934–0.969) | 0.950 (0.934–0.965) |
| ≥65 years | 513 | 0.915 (0.889–0.940) | 0.913 (0.887–0.939) | 0.907 (0.880–0.934) |
| **Sex** | | | | |
| Female | 454 | 0.936 (0.911–0.962) | 0.936 (0.910–0.961) | 0.936 (0.911–0.961) |
| Male | 738 | 0.937 (0.919–0.954) | 0.937 (0.919–0.954) | 0.929 (0.910–0.947) |
| **Early presenters** | | | | |
| Yes (≤3h) | 432 | 0.898 (0.867–0.929) | 0.900 (0.868–0.931) | 0.889 (0.855–0.922) |
| No (>3h) | 760 | 0.953 (0.938–0.968) | 0.953 (0.938–0.968) | 0.950 (0.936–0.964) |
| **Very early presenters** | | | | |
| Yes (≤2h) | 310 | 0.900 (0.865–0.936) | 0.900 (0.864–0.936) | 0.877 (0.837–0.917) |
| No (>2h) | 882 | 0.950 (0.935–0.964) | 0.949 (0.935–0.964) | 0.949 (0.935–0.963) |
| **Late presenters** | | | | |
| Yes (>12h) | 119 | 0.963 (0.931–0.995) | 0.964 (0.932–0.995) | 0.953 (0.919–0.988) |
| No (≤12h) | 1073 | 0.934 (0.919–0.950) | 0.934 (0.919–0.950) | 0.931 (0.915–0.946) |
| **Coronary artery disease** | | | | |
| Yes | 364 | 0.901 (0.868–0.933) | 0.898 (0.864–0.932) | 0.901 (0.868–0.935) |
| No | 828 | 0.951 (0.936–0.966) | 0.952 (0.937–0.967) | 0.946 (0.931–0.961) |
| **Ischemic ECG*** | | | | |
| Yes | 214 | 0.899 (0.858–0.940) | 0.898 (0.856–0.939) | 0.887 (0.843–0.931) |
| No | 970 | 0.939 (0.922–0.956) | 0.938 (0.921–0.956) | 0.935 (0.917–0.952) |
| **eGFR*** | | | | |
| <60 mL/min/1.73 $m^2$ | 197 | 0.902 (0.856–0.948) | 0.900 (0.854–0.947) | 0.882 (0.830–0.933) |
| ≥60 mL/min/1.73 $m^2$ | 984 | 0.941 (0.926–0.956) | 0.941 (0.926–0.957) | 0.941 (0.927–0.956) |

*Available ECG and eGFR counts are 1,184 and 1,181 of 1,192. Values are AUC (95% CI) in patients with all three measurements available. Abbreviations: AUC, area under the receiveroperating characteristic curve; ECG, electrocardiogram; eGFR, estimated glomerular filtration rate.

### Supplementary figure legends

#### Supplementary Figure 1 – Patient flow chart

Patient flow chart with in- and exclusion process during the recruitment period. Abbreviations: ED, emergency department; hs-cTnI, high-sensitivity cardiac troponin I; STEMI, ST-segment elevation myocardial infarction.

#### Supplementary Figure 2 – Diagnostic discrimination for NSTEMI in predefined subgroups

Forest plot of the AUC (95% CI) at ED presentation of the updated/commercial hs-cTnI-SPINCHIP, the original/precommercial hs-cTnI-SPINCHIP, and hs-cTnI-Architect for the diagnosis of NSTEMI in predefined subgroups, including patients with all three measurements available (n=1192). Abbreviations: AUC, area under the curve; CI, confidence interval; ED, emergency department; eGFR, estimated glomerular filtration rate; hs-cTnI, high-sensitivity cardiac troponin I; NSTEMI, non–ST-segment elevation myocardial infarction.

#### Supplementary Figure 3 – Performance of single-cutoff rule-out of NSTEMI in non-early presenters

Sensitivity, negative predictive value, and cumulative proportion of patients ruled out according to a single-cutoff rule-out approach of NSTEMI using the updated/commercial hs-cTnI-SPINCHIP assay concentrations at ED presentation with comparison to hs-cTnI-Architect. In this analysis early presenters were not eligible for direct rule-out (chest pain onset >3h). Abbreviations: CI, confidence interval; ED, emergency department; NPV, negative predictive value; NSTEMI, non–ST-segment elevation myocardial infarction.

#### Supplementary Figure 4 – Performance of the 0/1h- and 0/2h-algorithms in patients with available 1h and 2h samples

Performance of (A) the newly derived hs-cTnI-SPINCHIP 0/1h-algorithm and (B) the newly derived 0/2h-algorithm applied to the same patients with hs-cTnI-SPINCHIP concentrations available at 1h and 2h (n=529), triaging patients with suspected NSTEMI into rule-out, observe zone, and rule-in. *Chest pain onset >3h. Abbreviations: NPV, negative predictive value; NSTEMI, non–ST-segment elevation myocardial infarction; PPV, positive predictive value.

#### Supplementary Figure 5 – Five-year all-cause death according to the triage of the hs-cTnI-SPINCHIP algorithms

Kaplan-Meier curves for all-cause death within 5 years in patients triaged toward rule-out, observe zone, and rule-in by (A) the newly derived 0/1h-algorithm and (B) the newly derived 0/2h-algorithm. P-values were calculated with the log-rank test. Numbers at risk and cumulative events are shown below each panel. Abbreviations: hs-cTnI, high-sensitivity cardiac troponin I.

#### Supplementary Figure 6 – Five-year cardiovascular death or MI according to the triage of the hs-cTnI-SPINCHIP algorithms

Cumulative incidence of cardiovascular death or MI within 5 years in patients triaged toward rule-out, observe zone, and rule-in by (A) the newly derived 0/1h-algorithm and (B) the newly derived 0/2h-algorithm. Cumulative incidence functions account for the competing risk of noncardiovascular death. Abbreviations: hs-cTnI, high-sensitivity cardiac troponin I; MI, myocardial infarction.

### Supplementary Figure 1 – Patient flow chart

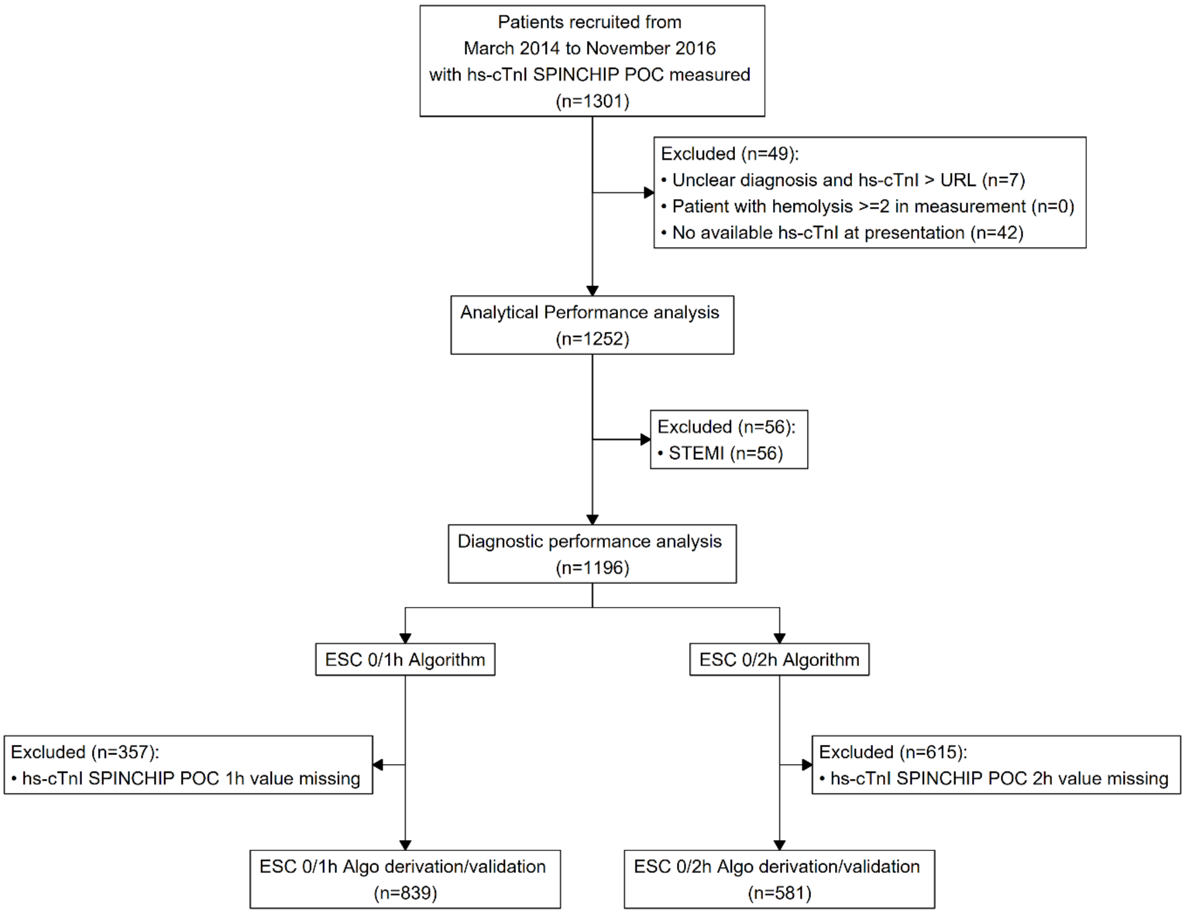

### Supplementary Figure 2 – Diagnostic discrimination for NSTEMI in predefined subgroups

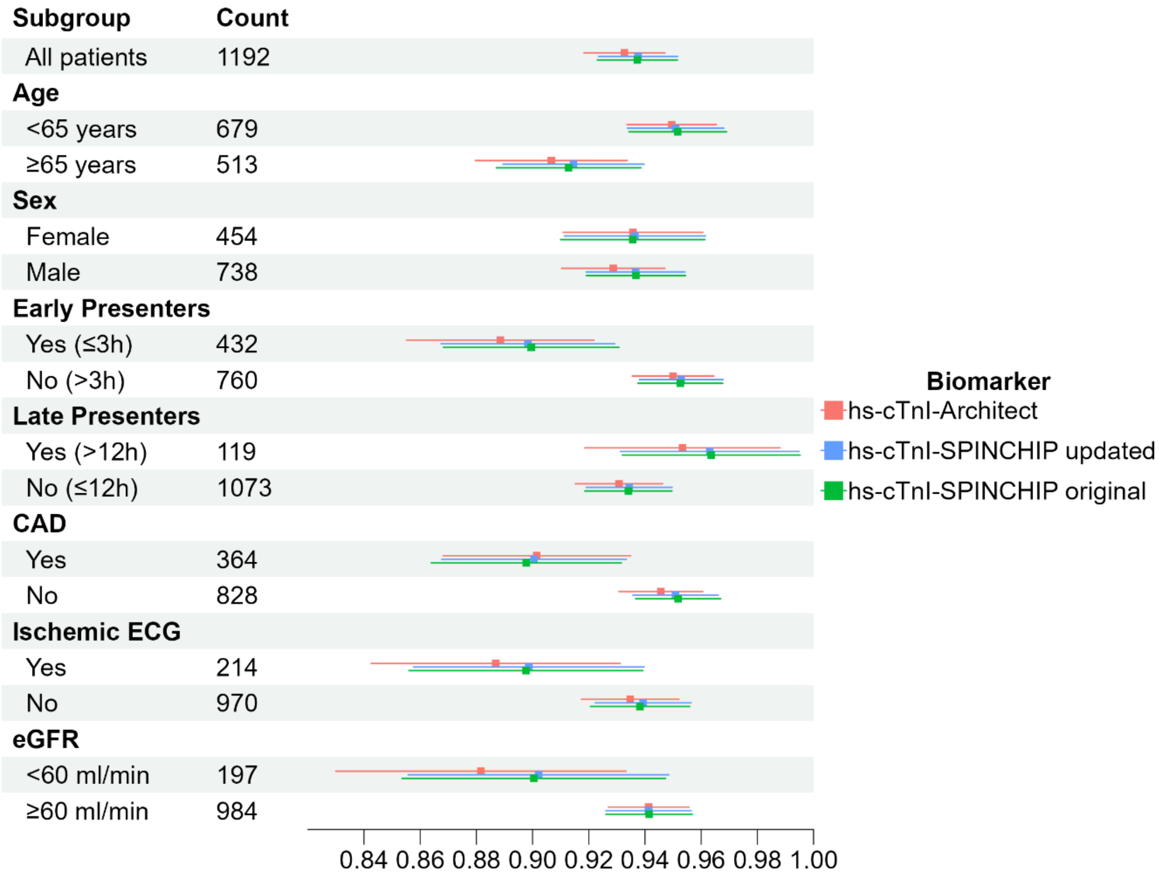

### Supplementary Figure 3 – Performance of single-cutoff rule-out of NSTEMI in non-early presenters

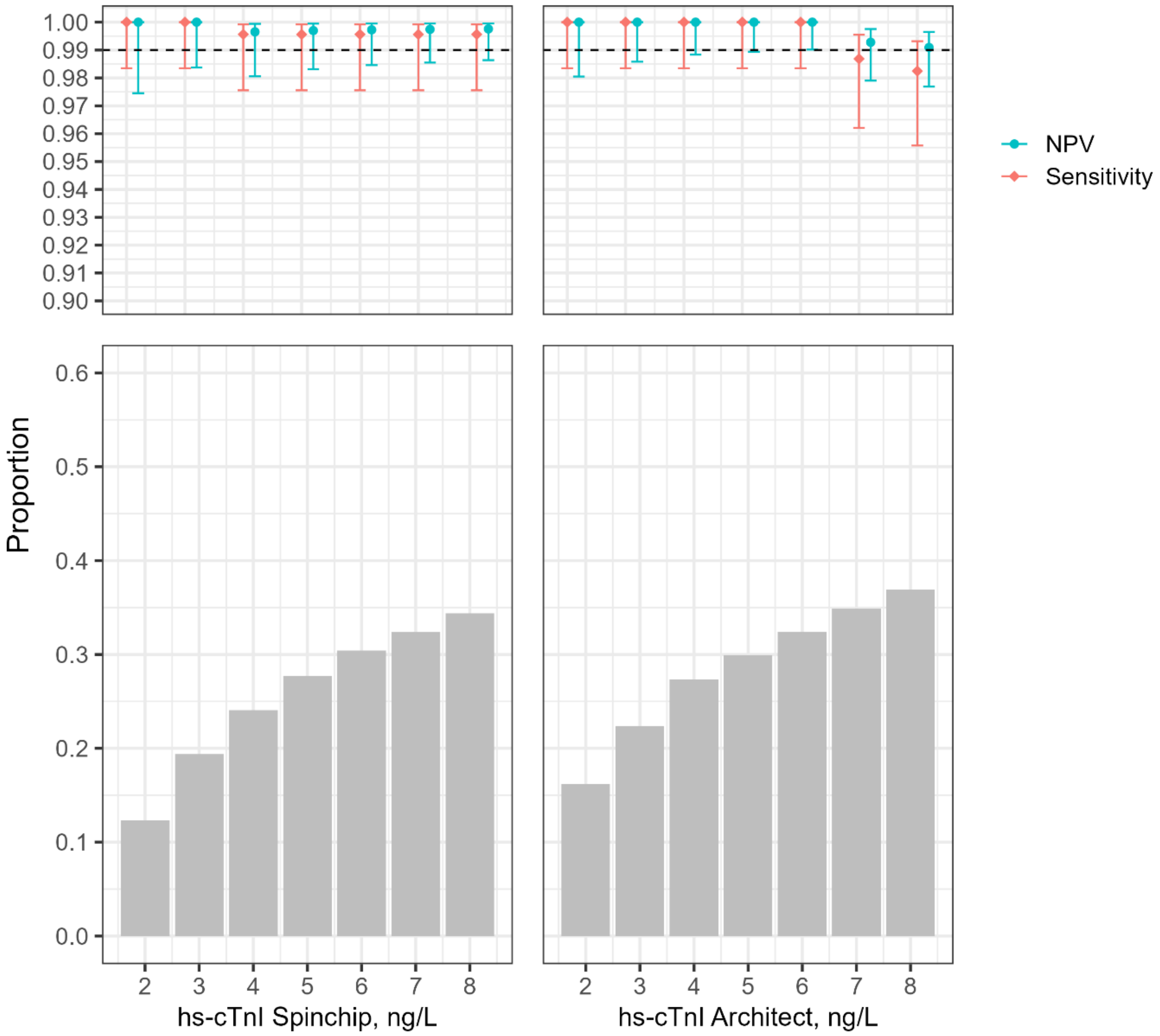

### Supplementary Figure 4 – Performance of the 0/1h- and 0/2h-algorithms in patients with available 1h and 2h samples

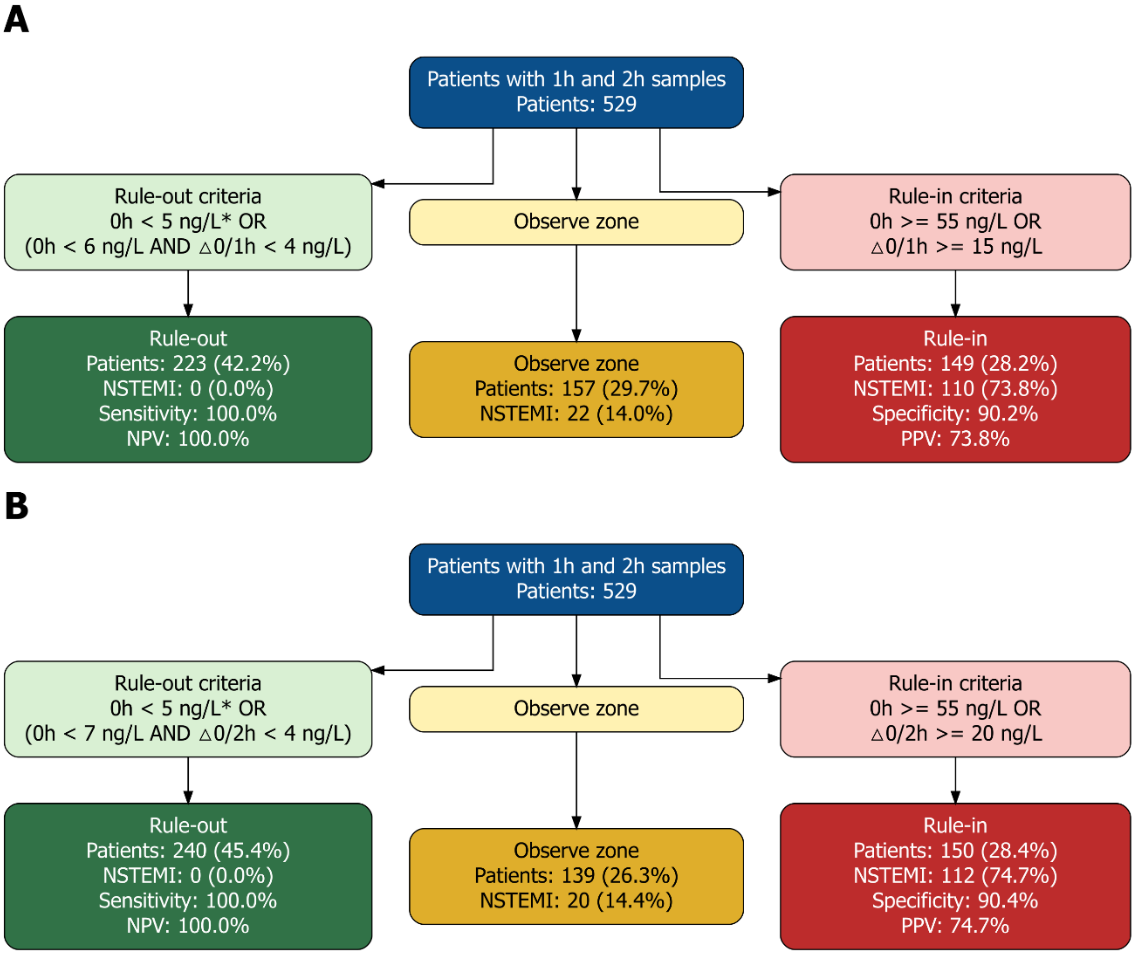


*If symptom onset > 3 hours

### Supplementary Figure 5 – Five-year all-cause death according to the triage of the hs-cTnI-SPINCHIP algorithms

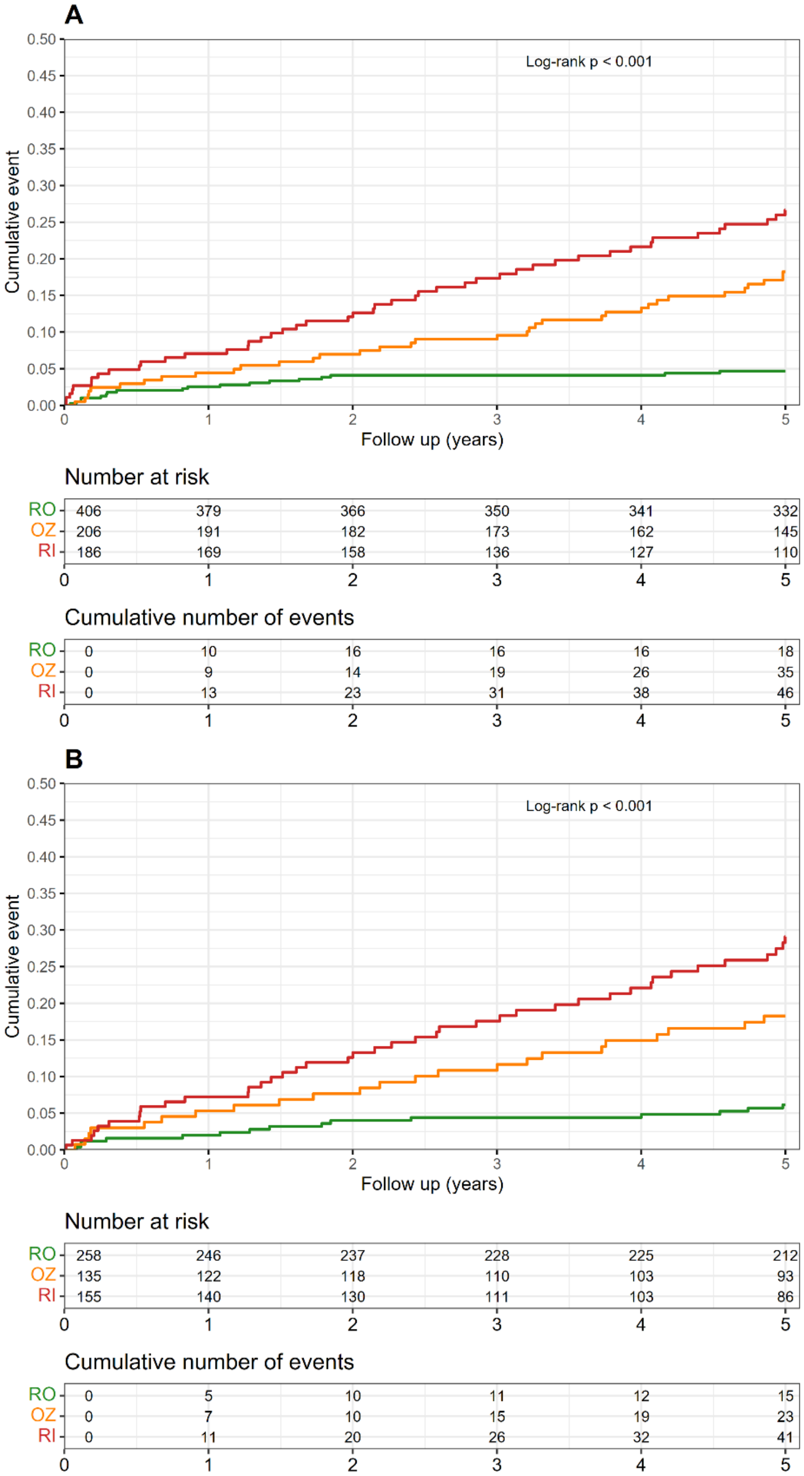



Number at risk

| | | | | | | |
|---|---|---|---|---|---|---|
| RO | 406 | 379 | 366 | 350 | 341 | 332 |
| OZ | 206 | 191 | 182 | 173 | 162 | 145 |
| RI | 186 | 169 | 158 | 136 | 127 | 110 |
| | 0 | 1 | 2 | 3 | 4 | 5 |

Cumulative number of events

| | | | | | | |
|---|---|---|---|---|---|---|
| RO | 0 | 10 | 16 | 16 | 16 | 18 |
| OZ | 0 | 9 | 14 | 19 | 26 | 35 |
| RI | 0 | 13 | 23 | 31 | 38 | 46 |
| | 0 | 1 | 2 | 3 | 4 | 5 |



Number at risk

| | | | | | | |
|---|---|---|---|---|---|---|
| RO | 258 | 246 | 237 | 228 | 225 | 212 |
| OZ | 135 | 122 | 118 | 110 | 103 | 93 |
| RI | 155 | 140 | 130 | 111 | 103 | 86 |
| | 0 | 1 | 2 | 3 | 4 | 5 |

Cumulative number of events

| | | | | | | |
|---|---|---|---|---|---|---|
| RO | 0 | 5 | 10 | 11 | 12 | 15 |
| OZ | 0 | 7 | 10 | 15 | 19 | 23 |
| RI | 0 | 11 | 20 | 26 | 32 | 41 |
| | 0 | 1 | 2 | 3 | 4 | 5 |

### Supplementary Figure 6 – Five-year cardiovascular death or MI according to the triage of the hs-cTnI-SPINCHIP algorithms

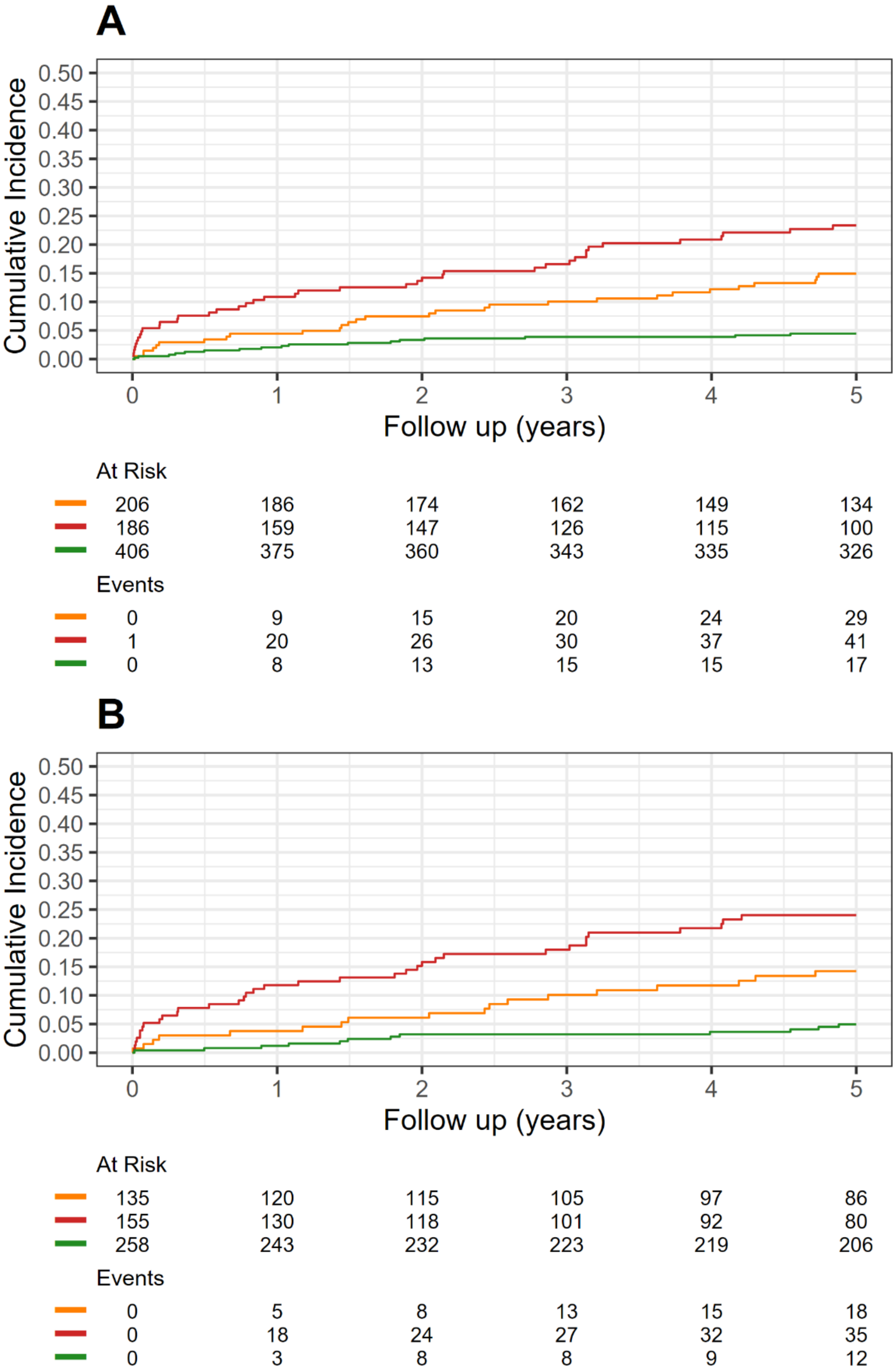



| | 0 | 1 | 2 | 3 | 4 | 5 |
|---|---|---|---|---|---|---|
| At Risk | | | | | | |
| | 206 | 186 | 174 | 162 | 149 | 134 |
| | 186 | 159 | 147 | 126 | 115 | 100 |
| | 406 | 375 | 360 | 343 | 335 | 326 |
| Events | | | | | | |
| | 0 | 9 | 15 | 20 | 24 | 29 |
| | 1 | 20 | 26 | 30 | 37 | 41 |
| | 0 | 8 | 13 | 15 | 15 | 17 |



| | 0 | 1 | 2 | 3 | 4 | 5 |
|---|---|---|---|---|---|---|
| At Risk | | | | | | |
| | 135 | 120 | 115 | 105 | 97 | 86 |
| | 155 | 130 | 118 | 101 | 92 | 80 |
| | 258 | 243 | 232 | 223 | 219 | 206 |
| Events | | | | | | |
| | 0 | 5 | 8 | 13 | 15 | 18 |
| | 0 | 18 | 24 | 27 | 32 | 35 |
| | 0 | 3 | 8 | 8 | 9 | 12 |
